# Depressive symptoms and brooding shape sleep links with amyloid and cognition

**DOI:** 10.64898/2026.12.11.26370226

**Authors:** Blandine Montagne, Natalie L. Marchant, Julie Leyrit, Edelweiss Touron, Stéphane Rehel, Mathis Mace, Brigitte Landeau, Françoise Bertran, Robin de Flores, Gaël Chételat, Géraldine Rauchs, Claire André, the Medit-Ageing Research Group

## Abstract

**Objective:** Sleep alterations may constitute a modifiable risk factor for Alzheimer’s disease (AD), but their associations with early disease biomarkers are heterogeneous. We investigated whether subclinical depressive and anxiety symptoms and repetitive negative thinking (RNT, including brooding and worry) moderate these associations.

**Methods:** Ninety participants (69.1±3.4 years; 62 women) from the Age-Well study underwent cognitive and psychoaffective assessments, polysomnography, MRI, and Florbetapir-PET. Multiple linear regressions examined whether psychoaffective symptoms (Geriatric Depression Scale, State-Trait Anxiety Inventory) and RNT (Rumination Response Scale-brooding score, Penn State Worry Questionnaire) moderated the associations between sleep and AD biomarkers (gray matter volume and amyloid burden in AD-vulnerable regions) or cognition (including changes in cognitive function over a mean follow-up of 4.6 years in a subsample of 63 participants).

**Results:** Poorer sleep (e.g., shorter sleep duration, lower sleep efficiency, greater sleep fragmentation, lower rapid eye movement [REM] sleep proportion) was associated with greater amyloid deposition and decline in executive functioning, only in participants with depressive symptoms or higher brooding levels (all interactions *p*<.05). A distinct, more isolated pattern emerged for worry: at higher levels of worry, greater REM sleep theta power was associated with poorer baseline attention/processing speed, while more frequent awakenings were associated with a more favorable cognitive trajectory (both interactions *p*<.04). Anxiety symptoms did not moderate sleep–brain or sleep–cognition associations.

**Interpretation:** Mild depressive symptoms and higher ruminative brooding shape the associations between poor sleep, brain health, and cognition. These findings may inform future prevention interventions and help identify individuals at higher AD risk.

## 1. INTRODUCTION

Aging is associated with progressive sleep changes, including increased sleep fragmentation, reduced sleep duration, especially of N3 sleep and its electroencephalographic (EEG) slow-wave activity (SWA)^1,2^. These alterations are further pronounced in patients with Alzheimer’s disease (AD), who also exhibit reduced rapid eye movement (REM) sleep proportion and slower REM sleep EEG activity^3,4^. Sleep disturbances have been associated with AD-related pathology (i.e., amyloid and tau burden) and neurodegeneration in cognitively unimpaired older adults^5^, as well as with cognitive decline and AD risk^6^. However, the relationships between sleep disturbances, early AD biomarkers, and cognitive decline are complex, with emerging evidence suggesting that several factors may moderate these associations^7^. In this context, psychoaffective symptoms may represent an important factor that interacts with sleep disturbances to increase AD risk.

Psychoaffective symptoms, especially depression and anxiety, are common among older adults^8^ and AD patients^9^. Depressive symptoms, even at mild or subclinical levels, have been related to brain and cognitive alterations suggestive of AD in older adults^10–12^. Furthermore, depression has been associated with an increased risk of dementia^13^, whereas evidence for anxiety remains less consistent^14,15^. In addition, repetitive negative thinking (RNT), a transdiagnostic cognitive process encompassing past-directed ruminative brooding and future-directed worry, may represent a shared mechanism linking psychoaffective factors and sleep disturbances to dementia risk^16^. RNT has also been associated with AD-related pathology and cognitive decline in older adults^17^.

Independently of AD, sleep disturbances are closely intertwined with psychoaffective health. They are consistently associated with an increased risk of developing depressive and anxiety symptoms, and are also a common feature of depression and anxiety^18–20^. In older adults, greater RNT has previously been associated with lower sleep efficiency^21^. Sleep difficulties, as well as actigraphy-derived sleep fragmentation and instability among amyloid-positive participants, have been associated with anxiety, depression, and RNT^22^. However, to our knowledge, no study has examined whether psychoaffective symptoms and/or RNT moderate the associations of objective sleep parameters with brain and cognitive integrity in older adults without cognitive or neuropsychiatric disorders.

The aim of this study was therefore to investigate whether psychoaffective symptoms and RNT moderate the associations between sleep disturbances and brain and cognitive integrity in older adults. Specifically, we examined whether depressive and anxiety symptoms, ruminative brooding, and worry moderated the associations between objective sleep parameters and (i) gray matter (GM) volume and amyloid burden; (ii) global cognition and domain-specific cognitive performance; and (iii) longitudinal cognitive change.

## 2. METHODS

### 2.1. Participants

The present study used data from the Age-Well randomized controlled trial (RCT) of the Medit-Ageing European project, sponsored by the French National Institute of Health and Medical Research (INSERM). The CPP Nord-Ouest III (Caen) gave ethical approval for the Age-Well RCT (trial registration number: EudraCT: 2016-002441-36; IDRCB: 2016-A01767-44; ClinicalTrials.gov Identifier: NCT02977819). Written informed consent was obtained from all participants before the examinations.

Participants were enrolled from November 2016 to March 2018. As described elsewhere^23^, participants were community-dwelling adults aged 65 years or older, native French speakers, retired for at least one year, had a minimum of 7 years of formal education, and performed within the normal range for their age and educational level on standardized cognitive tests. Main exclusion criteria included safety concerns related to magnetic resonance imaging (MRI) or positron emission tomography (PET), evidence of a major neurological or psychiatric disorder (including substance use disorder), history of cerebral disease, presence of a chronic disease or acute unstable illness, and current or recent medication that may interfere with cognitive functioning. Of note, participants had no evidence of major depressive disorder. Current depressive symptoms were assessed using the Montgomery-Åsberg Depression Rating Scale (MADRS)^24^, and participants with a score above 6, indicative of mild to major depressive disorder, were excluded. Two participants were excluded from secondary analyses for not meeting eligibility criteria (i.e., history of head trauma and diagnosis of amyotrophic lateral sclerosis during the study).

At baseline, participants notably underwent comprehensive psychoaffective and neuropsychological assessments, polysomnography (PSG), apolipoprotein E (APOE) genotyping, structural MRI, and ^18^F-Florbetapir PET imaging within 3 months. They were then randomly assigned to one of 3 arms: an 18-month meditation training intervention, an 18-month non-native (English) language training intervention, or a no-intervention condition. As intervention efficacy was outside the scope of this study, all longitudinal analyses were adjusted for intervention group. Participants subsequently underwent two longitudinal neuropsychological follow-ups, approximately 21 and 54 months after baseline. For longitudinal analyses, data from the subsample with available 54-month follow-up were used to maximize the interval from baseline (mean±SD follow-up duration: 4.6±0.1 years).

### 2.2. Behavioral measures

Subclinical depressive symptoms were assessed using the 15-item Geriatric Depression Scale (GDS)^25^, which assesses symptoms over the past week using binary responses (total score range: 0–15). Given the low and non-normally distributed scores resulting from prior screening for clinically significant depression, analyses focused on the presence (DepS; GDS>0) versus absence (NoDepS; GDS=0) of subclinical symptoms rather than symptom severity, as previously performed^12^. The distribution of depressive symptoms at the individual questionnaire-item level is presented in Fig S1. Anxiety symptoms were assessed using the 20-item trait subscale of the State-Trait Anxiety Inventory (STAI-B)^26^, which assesses general anxiety disposition using a 4-point Likert scale (total score range: 20–80). Ruminative brooding was assessed using the 5-item brooding subscale of the 22-item Rumination Response Scale (RRS)^27^, with each item also rated on a 4-point Likert scale (total score range: 5–20). Trait worry was assessed using the 16-item Penn State Worry Questionnaire (PSWQ)^28^, with each item rated on a 5-point Likert scale (total score range: 16–80). For all three scales, higher scores indicate greater symptom levels.

### 2.3. Sleep measures

#### Data acquisition

Participants underwent full-night PSG at home using an ambulatory device (Siesta^®^; Compumedics, Australia; see Supplementary Methods for acquisition details). Sleep macrostructure and continuity computed measures included total sleep time (TST, minutes), sleep onset latency (SOL, minutes), wake after sleep onset (WASO, minutes), sleep efficiency (SE, %), N1, N2, N3, and REM sleep proportions (% of TST), and the number of nocturnal awakenings per hour of sleep (awakening index). Participants with severe obstructive sleep apnea (OSA; apnea-hypopnea index [AHI]≥30 events/hour), uninterpretable respiratory recordings, or using continuous positive airway pressure (CPAP) treatment at baseline were excluded from all analyses, while those who initiated CPAP during follow-up were excluded from longitudinal analyses.

#### Spectral analyses

As previously reported^29^, spectral analyses were based on automatic scoring using the Aseega algorithm (version 4.1.71; PHYSIP, France)^30^, after automatic artifact rejection. For each participant, a systematic comparative visual check was performed with the hypnograms obtained from the visual scoring. Absolute EEG spectral power was computed from artifact-free 30-second epochs using the bipolar Cz-Pz derivation and a fast Fourier transform with a Hanning window. Spectral power was calculated for delta activity (0.1–4 Hz) during N3 sleep (i.e., SWA) and theta activity (4–8 Hz) during REM sleep. For each epoch, absolute power in these two frequency bands was normalized to the total spectral power. Participants were excluded from the corresponding spectral analyses if recordings were rejected by the ASEEGA algorithm (n=1), or if agreement between visual and automatic scoring was poor (κ≤0.40; n=2).

For descriptive purposes, baseline self-reported sleep disturbances, insomnia symptoms, and daytime sleepiness were assessed using the Pittsburgh Sleep Quality Index (PSQI)^31^, Insomnia Severity Index (ISI)^32^, and Epworth Sleepiness Scale (ESS)^33^, respectively.

### 2.4. Neuroimaging procedure

Participants underwent structural MRI and ^18^F-Florbetapir (AV45, Amyvid) PET imaging at the Cyceron Center (Caen, France) to measure GM volume and amyloid burden, respectively. Details on neuroimaging procedures are fully described in the Supplementary Methods.

T1-weighted anatomical images were segmented, spatially normalized to the Montreal Neurological Institute (MNI) template, and modulated using SPM12. High-resolution T2-weighted images of the medial temporal lobe (MTL) were acquired and used to segment MTL subregions. GM volumes were extracted from several MNI-space regions of interest (ROIs) sensitive to sleep, psychoaffective processes, and/or early AD pathology, including the posterior cingulate cortex (PCC), precuneus, anterior cingulate cortex (ACC), frontal cortex, amygdala, hypothalamus, and nucleus basalis of Meynert (NbM). ROIs were masked to exclude non-GM voxels, and values were averaged across hemispheres. In addition, hippocampus (HPC), entorhinal (ERC), perirhinal (PRC), and parahippocampal cortices (PHC) were segmented on native-space, high-resolution T2-weighted images using Automated Segmentation for Hippocampal Subfields (ASHS)^34^. Values were averaged across hemispheres and normalized to total intracranial volume.

Florbetapir-PET images were acquired 50–60 minutes post-injection, co-registered to native-space T1-weighted images and voxel-wise corrected for partial volume effects^35^. Native-space, PVE-corrected images were scaled using cerebellar GM as the reference region, yielding native-space SUVR images used for MTL extractions. For all other ROIs, PVE-corrected images were spatially normalized to the MNI template and scaled, yielding MNI-space SUVR images. Amyloid uptake was averaged across regions with high amyloid load in AD (frontal, temporal, and parietal cortices and precuneus) and converted to the Centiloid scale^36^ to provide a measure of global amyloid burden. For complementary analyses, amyloid was also extracted from MNI-space bilateral PCC, precuneus, ACC, and frontal cortex ROIs. For MTL subregions, PET SUVR values were extracted from native-space T1-weighted-derived ASHS segmentations^37^, with averaged left and right values.

### 2.5. Cognitive measures

All participants underwent a detailed neuropsychological assessment at baseline and follow-up, from which four domain-specific cognitive composite scores relevant to aging and early AD were derived: the Preclinical Alzheimer’s Cognitive Composite 5 (PACC-5), verbal episodic memory, executive functioning, and attention/processing speed. The specific tasks used to create them are described in the Supplementary Methods. Longitudinal cognitive change was computed as the difference between the follow-up and baseline composite scores, with positive values indicating performance improvement and negative values indicating performance decline. Participants without long-term follow-up data were excluded from longitudinal analyses. One participant had no executive functioning composite score at follow-up.

### 2.6. Statistical analyses

Statistical analyses were performed using R (version 4.4.2; http://www.r-project.org). Partial Spearman correlations adjusted for age, sex, education, and AHI assessed associations among sleep parameters and among behavioral measures. Benjamini–Hochberg FDR correction was applied separately to each correlation matrix.

#### Preliminary analyses

Separate multiple linear regression models assessed the direct associations between each objective sleep parameter and ROI-based GM volume, global amyloid burden, cognitive performance, and longitudinal cognitive change (n=63). Models controlled for age, sex, education, and AHI; longitudinal models also included baseline cognition and intervention arm. Given the sample sizes and potential violation of the distributional assumptions of standard parametric inference, significance was assessed using Freedman-Lane permutation tests (10,000 permutations), and 95% CIs were estimated from case-resampling bootstrap (2,000 resamples). Effects are reported as standardized coefficients (β) for comparison across models, with effect size expressed as ΔR² (variance explained beyond covariates). Benjamini-Hochberg FDR correction was applied separately for each sleep parameter within each outcome modality: GM volume (11 ROIs), cognitive performance (4 composite scores), and longitudinal cognitive change (4 composite scores). Global amyloid burden (Centiloid value), assessed as a single outcome, was not FDR-corrected. Associations were considered significant at *p*_FDR_<.05 (or *p*_unc._<.05 for Centiloid).

#### Primary analyses

Multiple linear regression models including a sleep × moderator interaction were then fitted to examine whether depressive symptom status (DepS *versus* NoDepS), trait anxiety symptom severity, ruminative brooding, and worry levels moderated the associations between sleep parameters and each brain and cognitive outcome. Models were fitted separately for each sleep parameter, outcome, and moderator, adjusting for age, sex, education, and AHI, as well as baseline cognition and intervention arm for longitudinal models. Models involving anxiety symptoms were additionally adjusted for depressive symptoms, and vice versa, to isolate their specific moderating effects. Secondary analyses examined sleep × moderator interactions for ROI-based amyloid SUVR using the same approach.

Statistical significance of interaction terms and 95% CIs were obtained using the same permutation and bootstrap procedures. For models involving depressive symptom status, bootstrap resampling was stratified by DepS group to maintain group proportions across resamples. For interaction effects, ΔR² was expressed relative to the corresponding main-effects model. The same FDR correction described above for preliminary analyses was applied. Significant interactions (*p*_FDR_<.05, or *p_unc._*<.05 for Centiloid) were then decomposed into simple slopes. For the DepS moderator, slopes were estimated in separate models for each group (using permutation *p*-values and bootstrap CIs, as above). For continuous moderators, slopes were estimated at the mean and ±1 SD of the moderator, with 95% CIs and two-tailed *p*-values derived from the joint bootstrap distribution of the sleep and interaction coefficients. Simple slopes are reported as unstandardized coefficients (B) to facilitate interpretation.

#### Sensitivity analyses

To assess robustness to additional adjustment for collinear psychoaffective measures identified in Figure S2, significant interaction models were re-estimated with the following covariates: worry (PSWQ) for sleep × DepS status models; anxiety (STAI-B) and worry (PSWQ), separately, for sleep × brooding models; and depressive symptoms (GDS), anxiety (STAI-B), and brooding (RRS), separately, for sleep × worry models. To assess generalizability, significant primary models were also re-estimated including participants with untreated severe OSA (n=36 cross-sectionally; n=19 longitudinally).

## 3. RESULTS

### 3.1. Sample characteristics

Of the 135 cognitively unimpaired older adults enrolled in the Age-Well RCT at baseline, 90 participants without severe OSA with available neuropsychological and psychoaffective examinations, sleep and neuroimaging data were included in the final analysis sample (Fig 1). Among them, 49 were classified as DepS and 41 as NoDepS. Participants had an average age of 69.1±3.4 years, and 68.9% were female (Table 1). Correlation matrices among sleep measures, and among psychoaffective and RNT measures are provided in Figure S2. Sixty-three participants were included in follow-up analyses (mean follow-up duration:4.6±0.1 years).

**Figure 1.**
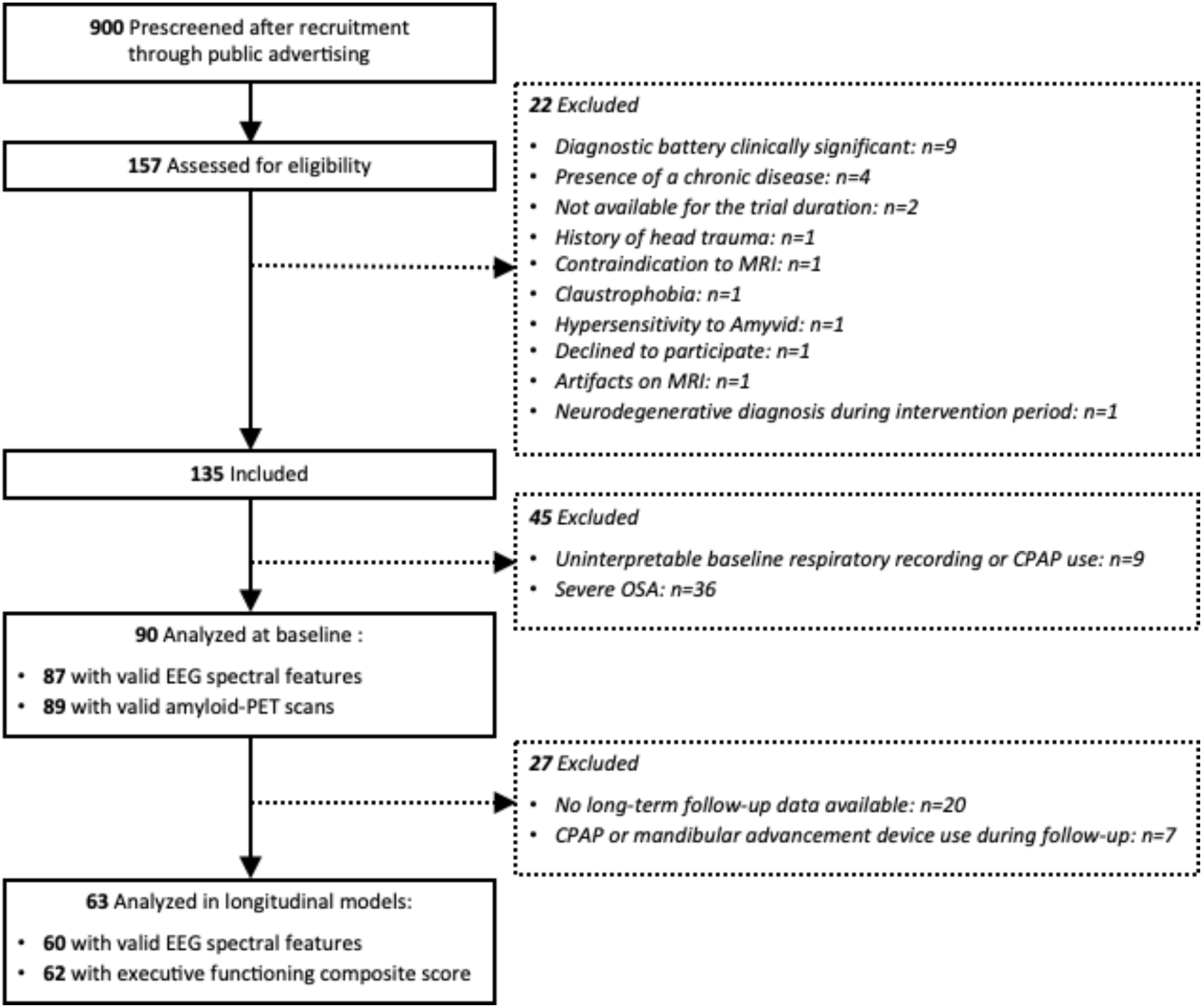
Flow diagram of the inclusion process. Abbreviations: CPAP, continuous positive airway pressure; EEG, electroencephalogram; MRI, magnetic resonance imaging; OSA, obstructive sleep apnea; PET, positron emission tomography.

**TABLE 1.** Participants’ characteristics at baseline (n=90)

| **Characteristic** | **Mean** | **SD** | **Minimum** | **Maximum** |
|---|---|---|---|---|
| ***Demographics and clinical data*** |  |  |  |  |
| Age (years) | 69.1 | 3.4 | 65.0 | 78.4 |
| Women, n (%) | 62 (68.9) |  |  |  |
| Education (years) | 13.1 | 3.2 | 7.0 | 22.0 |
| AHI (n/h) | 17.5 | 7.2 | 0.7 | 29.9 |
| Current sleep medication use, n (%)<sup>a</sup> | 4 (4.4) |  |  |  |
| *APOE* ε4 carrier, n (%)<sup>b</sup> | 23 (25.6) |  |  |  |
| Centiloid value<sup>c</sup> | 5.8 | 22.3 | -22.3 | 101.3 |
| MMSE total score | 29.1 | 1.0 | 26.0 | 30.0 |
| GDS total score | 1.4 | 1.9 | 0.0 | 11.0 |
| STAI-B total score | 34.7 | 7.3 | 20.0 | 54.0 |
| RRS brooding score<sup>c</sup> | 8.0 | 2.1 | 5.0 | 13.0 |
| PSWQ total score | 41.5 | 11.4 | 22.0 | 67.0 |
| Follow-up duration (years) | 4.6 | 0.1 | 4.3 | 4.8 |
| ***Self-reported sleep questionnaires*** |  |  |  |  |
| PSQI total score | 4.9 | 3.3 | 0.0 | 13.0 |
| ISI total score | 6.5 | 5.1 | 0.0 | 20.0 |
| ESS total score | 5.3 | 3.5 | 0.0 | 18.0 |
| ***Objective sleep parameters*** |  |  |  |  |
| TST (min) | 369.6 | 63.9 | 227.0 | 550.5 |
| SOL (min) | 20.6 | 15.1 | 0.0 | 88.5 |
| WASO (min) | 83.5 | 46.0 | 12.0 | 230.0 |
| SE (%) | 78.1 | 9.9 | 52.5 | 96.6 |
| N1 (%) | 11.9 | 5.5 | 3.5 | 31.3 |
| N2 (%) | 47.0 | 8.21 | 24.4 | 63.5 |
| N3 (%) | 21.8 | 9.4 | 1.9 | 48.1 |
| REM (%) | 19.3 | 4.9 | 3.2 | 33.3 |
| Awakening index (n/h) | 3.6 | 1.3 | 1.3 | 7.1 |
| Normalized N3 sleep delta power (%)<sup>d</sup> | 86.7 | 4.1 | 76.1 | 96.5 |
| Normalized REM sleep theta power (%)<sup>d</sup> | 17.7 | 3.8 | 8.6 | 27.2 |

NOTE. <sup>a</sup> Use of sleep medication on a regular basis (≥1/week), as determined by the PSQI item about sleep medication use during the last month. <sup>b</sup> *APOE* ε4 status is defined as carrying at least one copy of the ε4 allele. <sup>c</sup> Missing data for 1 individual. <sup>d</sup> Missing data for 3 individuals.
Abbreviations: AHI, apnea-hypopnea index; APOE ε4, ε4 allele of the Apolipoprotein E; GDS, Geriatric Depression Scale; ESS, Epworth Sleepiness Scale; ISI, Insomnia Severity Index; MMSE, Mini-Mental State Examination; PSQI, Pittsburgh Sleep Quality Index; PSWQ; Penn State Worry Questionnaire; REM, rapid eye movement sleep; RRS, Rumination Response Scale; SD, standard deviation; SE, sleep efficiency; SOL, sleep onset latency; STAI-B, Form Y-B of the State-Trait Anxiety Inventory; TST, total sleep time; WASO, wake after sleep onset.

### 3.2. Main effects of sleep on brain and cognitive integrity

Lower N3 sleep proportion was associated with lower GM volume of the frontal cortex (β=0.35, 95% CI [0.15–0.55], *p*_FDR_=.005), ACC (β=0.33, 95% CI [0.13–0.52], *p*_FDR_=.007), precuneus (β=0.41, 95% CI [0.19–0.58], *p*_FDR_=.002), amygdala (β=0.26, 95% CI [0.04–0.46], *p*_FDR_=.04), and hypothalamus (β=0.27, 95% CI [0.06–0.45], *p*_FDR_=.03), and lower N3 sleep delta power with lower ACC volume (β=0.40, 95% CI [0.22–0.56], *p*_FDR_=.002) (Table S1). Conversely, higher N1 sleep proportion was associated with lower ACC volume (β=−0.35, 95% CI [−0.54– −0.14], *p*_FDR_=.01), and higher N2 sleep proportion with lower frontal (β=−0.29, 95% CI [−0.49– −0.08], *p*_FDR_=.03) and precuneus (β=−0.34, 95% CI [−0.52– −0.12], *p*_FDR_=.02) volumes. Lower REM sleep proportion was associated with higher global amyloid load (β=−0.22, 95% CI [−0.48–0.13], *p*=.049).

No significant associations were observed between sleep parameters and baseline cognitive performance or longitudinal cognitive change.

### 3.3. Impact of psychoaffective symptoms and RNT on the links between sleep and brain integrity

#### Gray matter volume

Depressive symptoms moderated the association between WASO and PCC volume (β=−0.61, 95% CI [−0.95– −0.21], *p*_FDR_=.03; Table S2), such that greater WASO was associated with greater PCC volume in NoDepS participants only (B=0.55, 95% CI [0.02–1.12], *p*=.02). This interaction remained significant after additional adjustment for worry (β=−0.64; *p*=.002; Table S3), or after including severe OSA participants (β=−0.57; *p*=.003; Table S4).

Brooding moderated the association between REM sleep proportion and ACC GM volume (β=0.32, 95% CI [−0.01, 0.48], *p*_FDR_=.02; Table S2). The slope shifted from negative at low brooding levels to positive at higher brooding levels, although none of the simple slopes reached significance. This interaction remained significant after additionally adjusting for anxiety symptoms or worry (β=0.32, *p*=.002 for both models; Table S3), but was no longer significant after including participants with severe OSA (β=0.12; *p*=.19; Table S4).

No significant interactions were observed between sleep parameters and anxiety symptoms or worry on GM volume.

#### Amyloid deposition

Depressive symptoms moderated the associations between both TST (β=−0.62, 95% CI [−0.97– −0.15], *p*=.004) and REM sleep proportion (β=−0.59, 95% CI [−0.96–0.04], *p*=.01), and global amyloid uptake (Fig 2A, Table S2). In DepS participants only, disrupted sleep (i.e., shorter TST and lower REM sleep proportion) was associated with greater amyloid deposition. ROI-based analyses showed that this pattern was consistent across several regions, including the frontal cortex, PCC, precuneus, HPC, ERC, PRC, and PHC (Table S5). Of note, depressive symptoms also interacted with the awakening index on global amyloid uptake (β=0.70, 95% CI [−0.17–1.25], *p*=.004), though post-hoc analyses were non-significant. All interactions remained significant after additional adjustment for worry (Table S3). However, inclusion of severe OSA yielded consistent interactions with TST, whereas several interactions with REM sleep and awakening index were no longer significant (Table S4).

**Figure 2.**
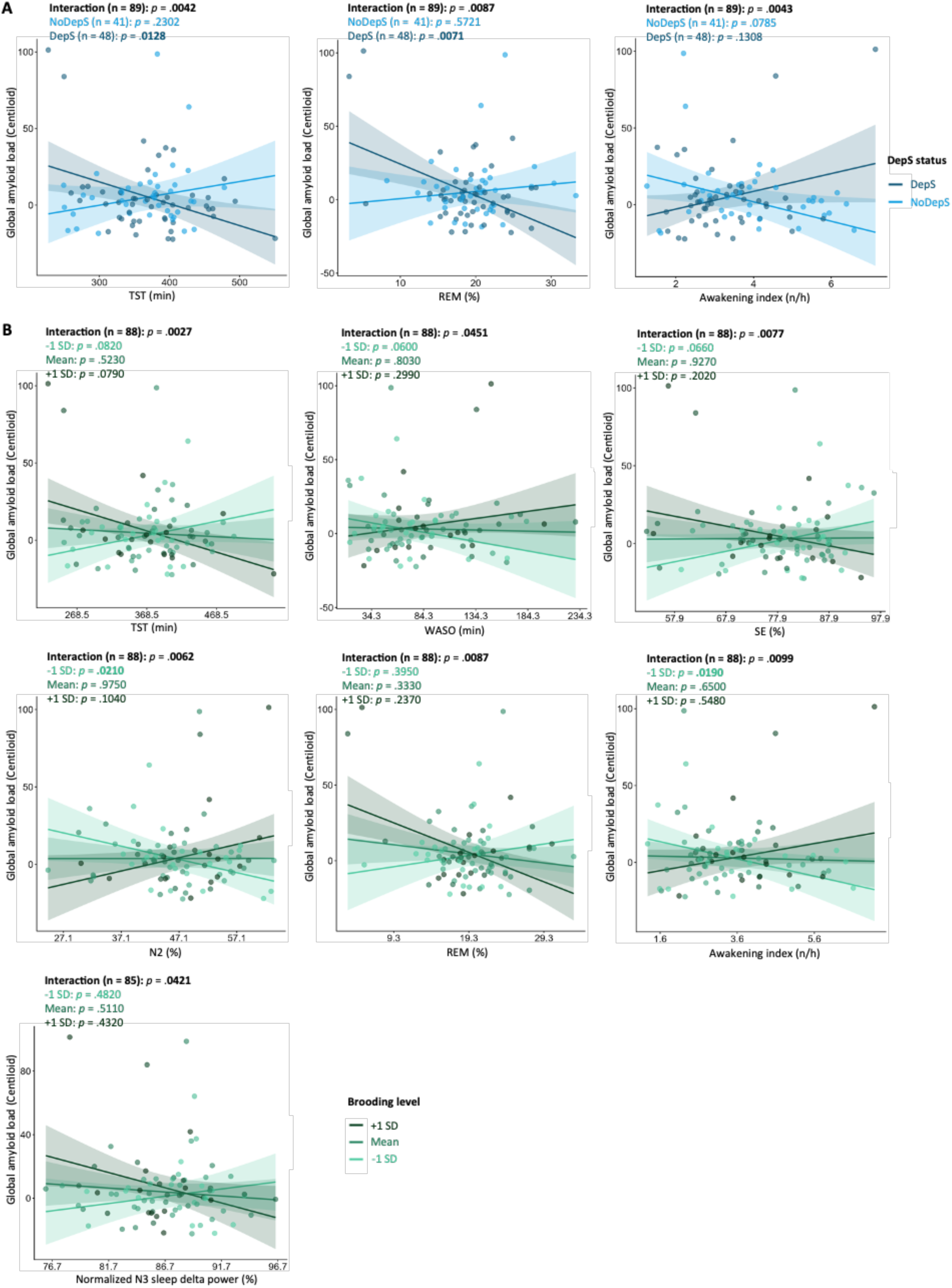
Impact of psychoaffective symptoms and RNT on the links between sleep and amyloid burden. Results of significant interactions between sleep and (A) depressive symptoms (DepS status) or (B) brooding (RRS-brooding score) on global amyloid load (Centiloid measure). Lines show model-predicted values, plotted separately for participants with (DepS) and without (NoDepS) subclinical depressive symptoms, or at three representative levels of brooding (mean, and ±1 SD from the mean level); points represent observed individual values. All models were adjusted for age, sex, education, and apnea-hypopnea index, as well as anxiety symptoms for models involving DepS status. Shaded bands represent model-based 95% confidence intervals. Interaction *p*-values reflect significance at the *p*<.05 level. Sample sizes vary across models due to missing data. Full statistical details are provided in Table S2. Abbreviations: DepS, subclinical depressive symptoms; REM, rapid eye movement; SD, standard deviation; SE, sleep efficiency; TST, total sleep time; WASO, wake after sleep onset.

Brooding interacted with several sleep parameters on global amyloid load (Fig 2B, Table S2), including TST (β=−0.32, 95% CI [−0.55– −0.01], *p*=.003), WASO (β=0.23, 95% CI [−0.02–0.59], *p*=.045), SE (β=−0.29, 95% CI [−0.56–0.01], *p*=.01), N2 sleep proportion (β=0.32, 95% CI [0.05–0.57], *p*=.01), REM sleep proportion (β=−0.30, 95% CI [−0.48– 0.27], *p*=.01), the awakening index (β=0.29, 95% CI [−0.12–0.49], *p*=.01), and N3 sleep delta power (β=−0.26, 95% CI [−0.52–0.21], *p*=.04). Again, these associations were observed across several ROIs (Table S5). For all models, poorer sleep (shorter TST, lower SE, greater WASO, higher N2 sleep proportion, lower REM sleep proportion, more frequent awakenings, and reduced N3 sleep delta power) was associated with greater amyloid deposition at higher levels of brooding. The inverse pattern was observed at lower levels, although most simple slopes were non-significant across brooding levels (Tables S2 and S5). All interactions remained significant after additional adjustment for anxiety symptoms or worry, except for the interaction between WASO and brooding on global amyloid load after additional adjustment for anxiety (*p*=.06; Table S3). When including participants with severe OSA, several interactions were no longer significant, notably those involving brooding and WASO, REM sleep proportion, and awakening index on global amyloid load (Table S4).

No interactions were found between sleep and anxiety symptoms or worry on amyloid load.

### 3.4. Impact of psychoaffective symptoms and RNT on the links between sleep and cognition

#### Baseline cognition

At baseline, worry levels significantly interacted with REM sleep theta power on attention/processing speed performance (β=−0.31, 95% CI [−0.51– −0.09], *p*_FDR_=.02; Fig 3, Table S6), such that greater REM sleep theta power was associated with poorer performance at higher levels of worry (*p*=.004). This interaction remained significant after adjusting for depressive symptoms (β=−0.34; *p*=.001), anxiety symptoms (β=−0.31; *p*=.005), or brooding (β=−0.29; *p*=.01; Table S7), or after including participants with severe OSA (β=−0.22; *p*=.02; Table S8). No other baseline interactions were observed.

**Figure 3.**
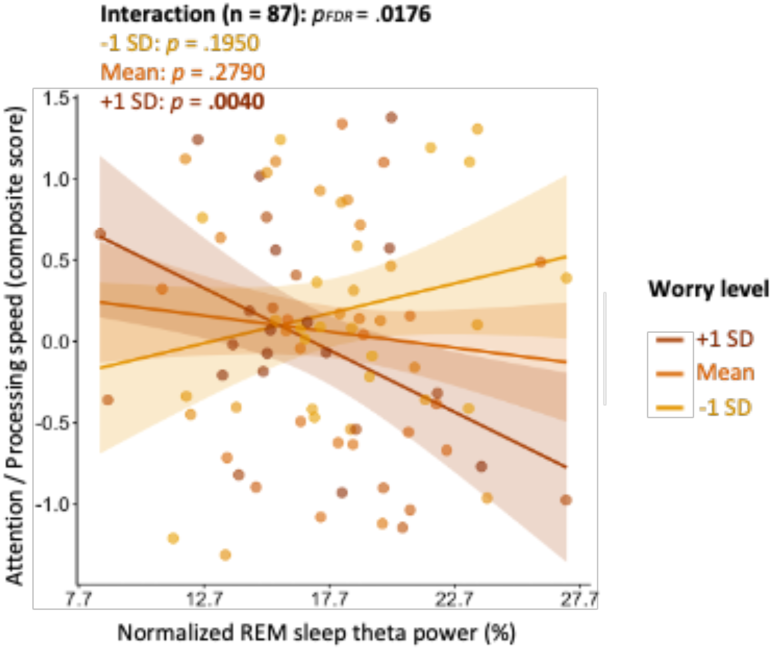
Impact of worry on the links between normalized REM sleep theta power and attention/processing speed. Results of significant interactions between normalized REM sleep theta power and worry (PSWQ score) on attention/processing speed performance. Lines show model-predicted values, plotted at three representative levels of worry (mean, and ±1 SD from the mean level); points represent observed individual values. The model is adjusted for age, sex, education, and apnea-hypopnea index. Shaded bands represent model-based 95% confidence intervals. Interaction *p*-value reflect significance after FDR correction. Full statistical details are provided in Table S6. Abbreviations: FDR, false discovery rate; PSWQ, Penn State Worry Questionnaire; REM, rapid eye movement; SD, standard deviation.

#### Longitudinal cognitive change

DepS status and brooding both significantly moderated the associations between several sleep parameters and changes in executive functioning, including TST (depressive symptoms: β=0.70, 95% CI [0.23– 1.11], *p*_FDR_=.02; brooding: β=0.36, 95% CI [0.11–0.65], *p*_FDR_=.02), WASO (depressive symptoms: β=−0.83, 95% CI [−1.22– −0.34], *p*_FDR_=.003; brooding: β=−0.36, 95% CI [−0.57– −0.06], *p*_FDR_=.04), and SE (depressive symptoms: β=0.86, 95% CI [0.38–1.26], *p*_FDR_=.002; brooding: β=0.34, 95% CI [0.11–0.56], *p*_FDR_=.03) (Fig 4A and B, Table S9). Post-hoc analyses indicated that, among participants with depressive symptoms or high levels of brooding, poorer sleep (i.e., shorter TST, higher WASO, and lower SE) was associated with a greater decline in executive functioning, although the WASO slope at +1SD level of brooding was not significant (all other *p*<.04). All interactions involving depressive symptom status remained significant after additionally adjusting for worry, and all interactions involving brooding remained significant after additionally adjusting for anxiety symptoms or worry, separately (all *p*<.04; Table S10). However, the interactions between depressive symptoms and TST, and between brooding and WASO and SE, were no longer significant after the inclusion of participants with severe OSA (all *p*>.05), while the others remained significant (all *p*<.003; Table S11).

**Figure 4.**
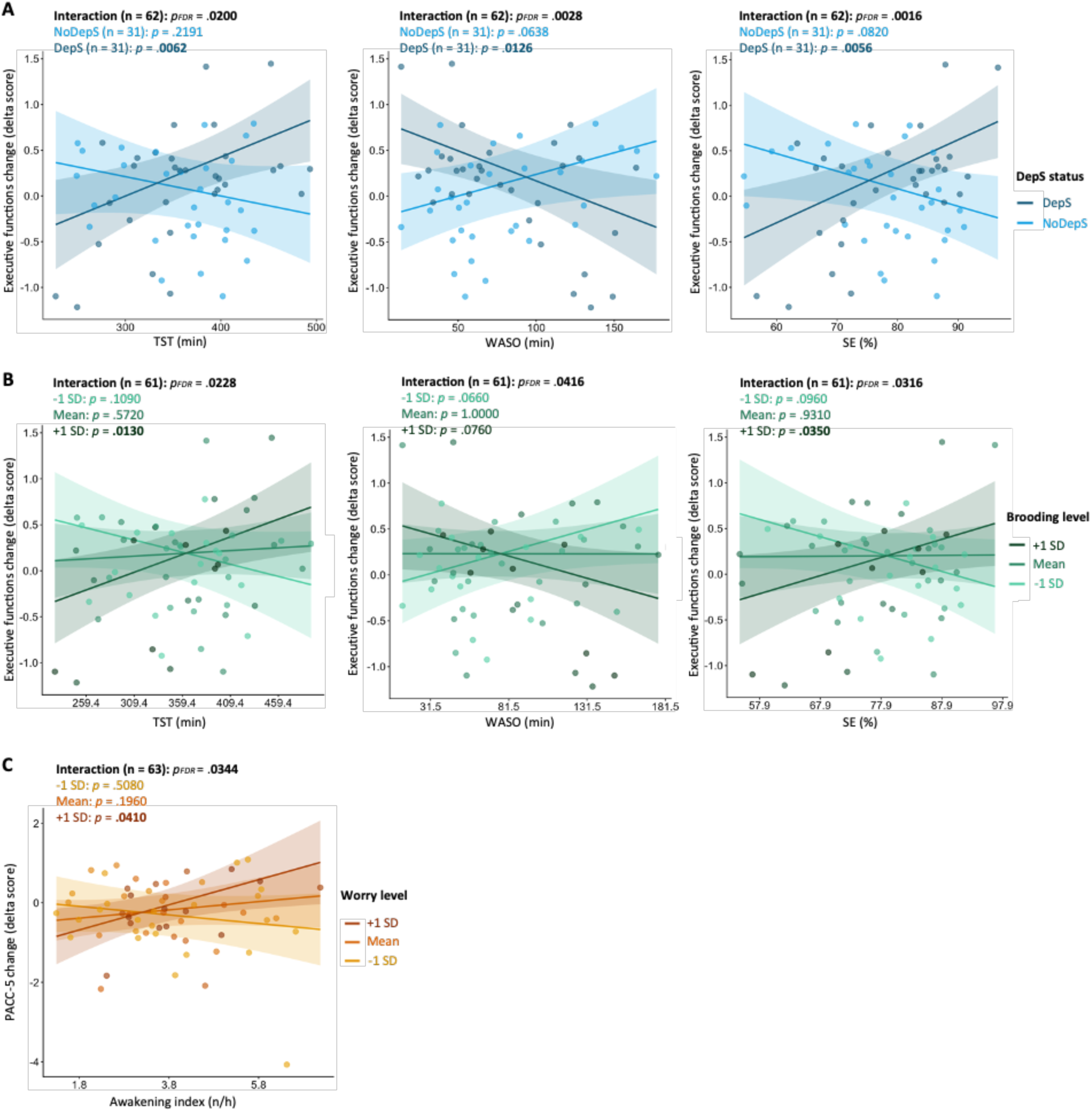
Impact of psychoaffective symptoms and RNT on the links between sleep and change in cognitive performance. Results of significant interactions between sleep parameters and (A) depressive symptoms (DepS status), (B) brooding (RRS-brooding score), or (C) worry (PSWQ score) on cognitive change over follow-up. Lines show model-predicted values, plotted separately for participants with (DepS) and without (NoDepS) subclinical depressive symptoms, or at three representative levels of brooding or worry (mean, and ±1 SD from the mean level); points represent observed individual values. All models were adjusted for age, sex, education, apnea-hypopnea index, baseline cognitive performance, and intervention arm, as well as anxiety symptoms for models involving DepS status. Shaded bands represent model-based 95% confidence intervals. Interaction *p*-values reflect significance after FDR correction. Sample sizes vary across models due to missing data. Full statistical details are provided in Table S9. Abbreviations: FDR, false discovery rate; PACC-5, Preclinical Alzheimer’s Cognitive Composite 5; SD, standard deviation; SE, sleep efficiency; TST, total sleep time; WASO, wake after sleep onset.

Worry also moderated the association between the awakening index and PACC-5 score changes (β=0.33, 95% CI [−0.04–0.57], *p*_FDR_=.03; Fig 4C; Table S9), with more frequent awakenings being associated with a more favorable trajectory at higher levels of worry (*p*=.04). This interaction remained significant after additional adjustment for depressive symptoms (*p*=.01), anxiety symptoms (*p*=.01), or brooding (*p*=.04; Table S10), or after inclusion of participants with severe OSA (*p*=.01; Table S11).

No significant interactions were observed between sleep parameters and anxiety symptoms on longitudinal cognitive change.

## 4. DISCUSSION

This study investigated whether psychoaffective symptoms and RNT moderate the associations between objective sleep parameters and GM volume, amyloid deposition, and cognition. Lower N3 sleep proportion and SWA were associated with reduced GM volume in the frontal cortex, ACC, precuneus, amygdala, and hypothalamus, while higher N1 and N2 sleep proportions were linked to lower regional volumes. Lower REM sleep proportion was marginally associated with higher amyloid load. No sleep parameter was related to baseline cognition or cognitive change. Beyond these main effects, interaction analyses showed that subclinical depressive symptoms and brooding moderated the associations between sleep and brain and cognitive integrity, with poorer sleep (e.g., shorter TST, lower REM sleep proportion, and greater sleep fragmentation) relating to greater amyloid burden and longitudinal decline in executive functioning in the presence of depressive symptoms or at higher brooding levels. Worry showed a distinct pattern, with associations emerging between greater REM sleep theta power and poorer baseline attention/processing speed performance, and more frequent awakenings and a more favorable longitudinal cognitive trajectory at higher worry levels. Few interactions emerged for GM volume, and anxiety symptoms did not significantly moderate sleep–brain or sleep–cognition associations. Together, these findings suggest that subclinical depressive symptoms and higher brooding levels may represent vulnerability factors exacerbating the associations between sleep disruption, amyloid deposition and subsequent cognitive decline in older adults.

In older adults, shorter sleep duration, greater sleep fragmentation, and N3 and REM sleep alterations have previously been associated with greater amyloid deposition^29,38–40^. A key finding in the present study was that poorer sleep, including shorter sleep duration and greater sleep fragmentation, was associated with greater amyloid burden in individuals with subclinical depressive symptoms and at higher brooding levels. Interestingly, in the same sample, greater actigraphy-derived sleep fragmentation and WASO have been associated with greater depressive symptoms and brooding levels in amyloid-positive participants only^22^, further supporting a close interplay between sleep disruption, psychoaffective factors and amyloid pathology. Although the cross-sectional nature of these associations precludes conclusions regarding directionality, these findings raise the possibility of mutually reinforcing relationships, whereby depressive and ruminative processes may increase vulnerability to sleep disruption, while disrupted sleep and amyloid pathology may, in turn, contribute to these psychoaffective symptoms. Beyond sleep fragmentation, depressive symptoms and brooding also moderated the associations of REM sleep proportion with amyloid deposition and, to a lesser extent, GM volume. This finding aligns with evidence implicating REM sleep alterations as a marker of AD-related pathophysiological processes^29,40,41^, beyond the more established role of slow-wave sleep, and suggests that depressive symptoms and brooding may confer greater vulnerability to REM sleep alterations. However, interactions involving REM sleep were no longer significant when including participants with severe OSA, which may reflect the predominance of respiratory events during REM sleep^42^. Brooding also moderated the association between non-REM sleep (i.e., SWA, N2 sleep proportion) and global amyloid burden, consistent with previous evidence linking NREM sleep alterations to greater amyloid deposition^43^. Of note, only two interactions emerged for GM volume and should be interpreted cautiously. Greater WASO was associated with greater PCC volume in participants without depressive symptoms, while brooding moderated the association between REM sleep proportion and ACC volume. In contrast, lower N3 sleep proportion was associated with reduced GM volume across several regions in the main effects analyses. This suggests that associations between N3 sleep and brain structure may be less dependent on psychoaffective factors and RNT.

Beyond brain integrity, while no association was found between sleep and baseline cognition or cognitive change in the whole sample, poorer sleep (i.e., shorter TST, lower SE, and greater WASO) was associated with greater longitudinal decline in executive functioning in the presence of depressive symptoms or at higher brooding levels. These interactions were restricted to executive functioning, which aligns with the prefrontal circuitry vulnerability model, according to which sleep supports prefrontal functioning, on which executive functions strongly rely^44^. Depressive symptoms and brooding may further increase vulnerability within this network by interfering with attentional control processes, potentially reducing the capacity to compensate for sleep-related deficits^45^. This is consistent with studies showing that lower actigraphy-derived SE and greater WASO predict executive decline in older men^46^, and that shorter sleep duration and greater sleep fragmentation predict incident dementia and faster cognitive decline in older adults^6,47^. The absence of interactions involving depressive symptoms or brooding at baseline may suggest greater sensitivity of longitudinal assessments to subtle cognitive changes.

Overall, these moderating effects were most consistently observed for subclinical depressive symptoms and brooding, rather than anxiety and worry. Marchant and Howard^16^ proposed the Cognitive Debt hypothesis, according to which RNT may contribute to the increased risk of AD associated with sleep disturbances, depression, and anxiety. In line with this framework, our results suggest that RNT, particularly brooding, may contribute to cumulative vulnerability by exacerbating the adverse effects of disrupted sleep on brain and cognitive health. The moderating effects observed for amyloid burden and longitudinal executive decline further raise the possibility of a self-reinforcing cycle between poor sleep, RNT, and AD pathology.

At higher worry levels, greater REM sleep theta power was associated with poorer baseline attention/processing speed performance, while more frequent awakenings were unexpectedly associated with a more favorable longitudinal PACC-5 trajectory. These isolated interactions warrant cautious interpretation as underlying mechanisms are unclear, but one might hypothesize that high worriers could be more inclined to engage in protective behaviors (e.g., health monitoring, cognitive or physical activity) that might mitigate the cognitive effects of disturbed sleep.

Study strengths include the combination of polysomnography, multimodal imaging, and longitudinal cognitive follow-up to investigate the interplay between sleep, neurodegeneration, psychoaffective symptoms, and RNT. Excluding individuals with severe OSA from primary analyses limited its potential confounding effects, while sensitivity analyses assessed the robustness of the findings to this common comorbidity. However, some limitations should be acknowledged. Cross-sectional analyses preclude conclusions regarding directionality, and the relatively modest sample size calls for replication in larger cohorts. Participants had only subclinical levels of depression and brooding, limiting the generalizability to individuals with clinical depression. Some interactions, particularly those involving REM sleep proportion, WASO, and awakening index, were no longer significant after including individuals with severe OSA, highlighting its potential confounding effect. Future studies should also assess tau pathology to provide a more comprehensive assessment of AD-related processes. Still, these findings may have implications for prevention. Individuals with subclinical depressive symptoms or higher brooding may particularly benefit from interventions targeting sleep disturbances, psychoaffective symptoms, and rumination, such as cognitive-behavioral therapy for insomnia or rumination-focused interventions^48^, to potentially reduce AD risk.

In conclusion, our findings suggest that psychoaffective symptoms and RNT shape the associations between sleep and brain and cognitive health in cognitively unimpaired older adults. Poorer sleep was more strongly associated with greater amyloid deposition and subsequent executive decline in individuals with subclinical depressive symptoms and higher ruminative brooding, suggesting greater vulnerability to the adverse effects of sleep disruption. These findings may help identify individuals who could particularly benefit from prevention strategies to promote healthy cognitive aging.

## Acknowledgments

This work was carried out as part of the SENPSY project, supported by the French National Research Agency (Agence Nationale de la Recherche [ANR]) under the JCJC program (grant number: ANR-25-CE37-1346; doi.org/10.67599/ANR-25-CE37-1346; PI: C.A.). B.M. is funded by Fondation Perce-Neige. C.A. is funded by INSERM as part of the INSERM-FRQS Bilateral Collaborative Research Program on « Neurocognitive Aging », and by the Fondation Recherche Alzheimer (SOMNORISK project). E.T. is supported by a grant from the Fondation Vaincre Alzheimer, BrightFocus Foundation (Postdoctoral grant) and the WHAM Investigators Fund. We used data from the Age-Well RCT, which is part of the Medit-Ageing project, funded through the European Union’s Horizon 2020 Research and Innovation Program (grant number 667696), Institut National de la Santé et de la Recherche Médicale (INSERM), Région Normandie, and Fondation d’entreprise MMA des Entrepreneurs du Futur. Data acquisition was performed on a facility of France Life Imaging network (grant ANR-11-INBS-0006). Funding sources were not involved in the study design, data acquisition, analysis, interpretation, or manuscript writing. The authors acknowledge all the participants of the study and all members of the Medit-Ageing Research Group for their contribution (Table S12). We are grateful to the Cyceron MRI-PET staff for their contribution to neuroimaging data acquisition, Florence Mézenge, Marion Delarue, and Oriane Hébert for their help with data acquisition, as well as Aurélia Cognet and Géraldine Poisnel for their administrative support.

## Author Contributions

B.M., N.L.M., G.C., G.R., and C.A. contributed to the conception and design of the study. B.M., J.L., S.R., M.M., E.T., B.L., F.B., R.D.F., G.R., and C.A. contributed to data acquisition and analysis. B.M., G.R., and C.A. contributed to manuscript drafting or figure preparation. All authors reviewed and approved the manuscript. Members of the Medit-Ageing Research Group and their respective contributions are detailed in Table S12.

## Data Availability

The data underlying this report are made available on request following a formal data sharing agreement and approval by the consortium and executive committee (https://neuropresage.fr/silver-sante-study). The material can be mobilized, under the conditions and modalities defined in the Medit-Ageing Charter, by any research team belonging to an Academic for carrying out a scientific research project relating to the scientific theme of mental health and well-being in older people. The material may also be mobilized by non-academic third parties, under conditions, in particular financial, which will be established by a separate agreement between INSERM and the said third party. Data sharing policies described in the Medit-Ageing Charter are in compliance with our ethics approval and guidelines from our funding body.

## Use of Artificial Intelligence

Artificial intelligence (Claude, Anthropic, Sonnet 5.5; ChatGPT, OpenAI, GPT-5.6 Luna; DeepL Write, DeepL SE, 2026; Grammarly, Superhuman Platform Inc., version 1.2.300.1965) was used to assist with statistical code development and manuscript editing.

