## Supplementary Material for "Depressive symptoms and brooding shape sleep links with amyloid and cognition"



- Supplementary Online Material ... 1
- Supplementary Methods ... 3
  - Sleep measures ... 3
    - Data acquisition ... 3
  - Neuroimaging data acquisition and analysis ... 3
    - Structural MRI ... 3
    - PET imaging ... 4
    - ROI-based extractions ... 4
    - Centiloid value ... 5
  - Cognitive assessment ... 6
    - PACC-5 score ... 7
    - Episodic Memory composite score ... 7
    - Executive Functioning composite score ... 7
    - Attention/speed composite score ... 7
- Supplementary Figures ... 8
  - FIGURE S1. Distribution of depressive symptoms according to the 15-item Geriatric Depression Scale (GDS) items[19] ... 8
  - FIGURE S2. Partial correlation matrices among sleep measures and among behavioral measures (psychoaffective symptoms and RNT). ... 9
- Supplementary Results ... 10
  - TABLE S1. Significant associations between sleep parameters and imaging outcomes ... 10
  - TABLE S2. Significant interactions between sleep parameters and psychoaffective symptoms and repetitive negative thinking on imaging outcomes and post-hoc simple-slope analyses ... 11
  - TABLE S3. Sensitivity interaction models between sleep parameters and psychoaffective symptoms and repetitive negative thinking on imaging outcomes, with additional covariate adjustment ... 13

- TABLE S4. Sensitivity interaction models between sleep parameters and psychoaffective symptoms and repetitive negative thinking on imaging outcomes, including participants with severe OSA ... 17
- TABLE S5. Significant interactions between sleep parameters and psychoaffective symptoms and repetitive negative thinking on ROI-based amyloid load and post-hoc simple-slope analyses ... 20
- TABLE S6. Significant interaction between normalized REM sleep theta power and worry on attention/processing speed performances and post-hoc simple slope analyses ... 24
- TABLE S7. Sensitivity interaction model between normalized REM sleep theta power and worry on attention/processing speed performances, with additional covariate adjustment ... 25
- TABLE S8. Sensitivity interaction model between normalized REM sleep theta power and worry on attention/processing speed performances, including participants with severe OSA ... 26
- TABLE S9. Significant interactions between sleep parameters and psychoaffective symptoms and repetitive negative thinking on cognitive change over time and post-hoc simple-slope analyses ... 27
- TABLE S10. Sensitivity interaction models between sleep parameters and psychoaffective symptoms and repetitive negative thinking on cognitive change over time, with additional covariate adjustment ... 29
- TABLE S11. Sensitivity interaction models between sleep parameters and psychoaffective symptoms and repetitive negative thinking on cognitive change over time, including participants with severe OSA ... 30

The Medit-Ageing Research Group ... 31

- TABLE S12. Collaborators - The Medit-Ageing Research Group ... 31

References ... 34

### Supplementary Methods

#### Sleep measures

##### *Data acquisition*

Participants underwent a full-night PSG at home using an ambulatory device (Siesta®; Compumedics, Australia). Of the 90 participants included, 62 (68.9%) underwent a habituation night, which was not included in the analyses. The PSG montage included an electroencephalogram (EEG), electrooculogram, electrocardiogram, and chin electromyogram, as well as monitoring of respiratory movements using thoracic and abdominal belts, respiratory airflow using nasal and oral thermistors, and oxygen saturation using a finger pulse oximeter. For EEG recording, 20 electrodes were placed on the scalp according to the international 10–20 system (Fp1, Fp2, F3, F4, F7, F8, Fz, C3, C4, Cz, T3, T4, P3, P4, Pz, O1, O2, vertex ground, and a bi-mastoid reference), with electrode impedances maintained below 5 kΩ. EEG signals were digitized at a sampling rate of 256 Hz and band-pass filtered between 0.3 and 35 Hz. Sleep recordings were visually scored in 30-second epochs by trained experts in accordance with the standard scoring criteria of the American Academy of Sleep Medicine (AASM)[1].

#### Neuroimaging data acquisition and analysis

Participants underwent structural MRI and a 18F-florbetapir (AV45, Amyvid) PET scan at the Cyceron Center (Caen, France), using a Philips Achieva 3T Scanner and a Discovery RX VCT 64 PET-CT scanner (General Electric Healthcare), respectively, to measure gray matter (GM) volume and amyloid burden, respectively.

##### *Structural MRI*

T1-weighted anatomical images were acquired using a 3D fast-field echo sequence (3D-T1-FFE sagittal, repetition time (TR) = 7.1 ms, echo time (TE) = 3.3 ms, flip angle = 6°, 180 slices with no gap, slice thickness = 1 mm, field of view (FoV) = 256 × 256 mm2, in-plane resolution = 1 × 1 mm2), and segmented using fluid-attenuated inversion recovery images (3D-IR sagittal, TR = 4,800 ms, TE = 272 ms, inversion time (TI) = 1,650 ms, flip angle = 40°, 180 slices with no gap, slice thickness = 1 mm, FoV = 250 × 250 mm2, in-plane resolution = 0.98 × 0.98 mm2). The segmented images were spatially normalized to the Montreal Neurological Institute (MNI) template and modulated using the SPM12 segmentation procedure.

In addition, two high-resolution T2-weighted structural images were acquired perpendicularly to the long axis of the hippocampus (TR = 5,310 ms, TE = 110 ms, flip angle = 90°, 23 slices, slice thickness = 2.5 mm, FOV = 140 x 111 mm2, matrix = 352 x 352, in-plane resolution = 0.398 x 0.398 mm2, acquisition time = 3min43). The two images were co-registered and averaged using SPM12.

##### ***PET imaging***

A transmission scan was performed for attenuation correction before PET acquisition. Florbetapir-PET scans were acquired over 10 minutes beginning 50 minutes after the intravenous injection of ~ 4 MBq/kg of 18F-florbetapir (resolution = 3.76 x 3.76 x 4.9 mm3, FoV = 157 mm, voxel size = 1.95 x 1.95 x 3.27 mm3). The florbetapir-PET images were reconstructed from 50-60 minutes post-injection. The PET images were co-registered to each participant’s native-space T1-weighted images and voxel-wise corrected for partial volume effects (PVE), using the two-compartmental voxel-wise Müller-Gärtner method[2]. The native-space, PVE-corrected images were quantitatively scaled using the cerebellar GM as the reference region, yielding native-space standardized uptake value ratio (SUVR) images used for medial temporal lobe (MTL) extractions (see below). For all other regions of interest (ROIs), native-space, PVE-corrected images were further spatially normalized to the MNI template by applying the deformation parameters derived from the T1-weighted segmentation procedure, and were then quantitatively scaled, yielding MNI-space SUVR images.

##### ***ROI-based extractions***

The average GM volume and amyloid load were extracted from the normalized, processed images in the following ROIs: the posterior cingulate cortex (PCC), precuneus, the anterior cingulate cortex (ACC; AAL atlas[3]), and the frontal cortex (a composite ROI comprising the dorsolateral superior frontal gyrus, middle frontal gyrus, inferior frontal gyrus [opercular and triangular parts], superior medial frontal gyrus, supplementary motor area, paracentral lobule, superior medial orbital frontal gyrus, inferior frontal gyrus [pars orbitalis], gyrus rectus, medial, anterior, posterior and lateral orbital gyri, and olfactory cortex; AAL3 atlas[4]), as well as the amygdala (Neuromorphometrics atlas, as implemented in the CAT12 toolbox; http://Neuromorphometrics.com/), the hypothalamus (mask created in MNI space with the create_mask.py script from the Atlaskit package on GitHub with a probabilistic threshold of 10% for binarization[5]), and the nucleus basalis of Meynert (NbM; corresponding to the Ch4 region of the basal forebrain, as implemented in the JuBrain Anatomy Toolbox, version 2.2[6]) for GM volumes. Each ROI was resliced and masked to exclude non-GM voxels before data extraction. GM volume and SUVR values were averaged across hemispheres.

Additionally, MTL subregion GM volumes, including the anterior and the posterior hippocampus, the entorhinal cortex (ERC), Brodmann areas 35 and 36, as components of the perirhinal cortex (PRC), and the parahippocampal cortex (PHC), were automatically estimated on averaged high-resolution T2-weighted images in native space using the Automated Segmentation for Hippocampal Subfields (ASHS) software[7] together with a custom atlas[8,9]. Since PET images were co-registered to native-space T1-weighted images, and given that the spatial resolution of PET data is substantially lower than that offered by high-resolution T2-weighted imaging, MTL subregions were additionally segmented using the ASHS T1-weighted MRI pipeline[10]. For both T1-weighted and high-resolution T2-weighted derived MTL segmentations, rigorous quality control was performed by visually evaluating the segmentation of each subregion for all participants, and failed segmentations were manually edited when feasible or otherwise discarded. The anterior and posterior hippocampus segmentations were combined to obtain a whole-hippocampus (HPC) ROI, and the Brodmann area 35 and 36 segmentations were combined to obtain a PRC ROI. GM volumes were extracted from the T2-weighted-derived ASHS masks, while PET PVE-corrected SUVR values were extracted from the T1-weighted-derived ASHS masks, both in native space. Left and right volumes and SUVR values were averaged (or only the available hemisphere was used when the contralateral segmentation was discarded). Volumetric measures were normalized to TIV, which was calculated using SPM12 by summing the volumes of the GM, white matter, and cerebrospinal fluid, to account for interindividual variability in head size.

##### ***Centiloid value***

Additionally, amyloid uptake was extracted and averaged across the typical regions with high amyloid load in AD, including the frontal, temporal, and parietal cortices and precuneus[11]. SUVRs were then converted to the Centiloid scale following the standardized procedure of Klunk et al.[11], adapted for florbetapir SUVRs[12].

The Centiloid project aimed to develop a standardized PET processing pipeline and to provide a method for converting tracer-specific amyloid-binding metrics into a common scale[11,12].

In our team, PET data were processed and analyzed in accordance with the validation framework established by Klunk et al. (2015). As a first step, the original Centiloid calibration was independently replicated using the original PiB-PET dataset provided by GAAIN. PiB-PET images were processed with SPM12 according to the procedures described by Klunk et al.[11]. Cortical composite SUVRs were then extracted using the standard Centiloid cortical composite volume of interest, encompassing AD-sensitive regions, including the frontal, temporal and parietal cortices, the precuneus, the anterior striatum and the insular cortex, with the whole cerebellum as reference region. This initial step enabled us to reproduce the reference anchor points corresponding to 0 and 100 Centiloids and to verify that the resulting calibration met the validation criteria recommended by Klunk et al.[11], thereby confirming the correct implementation of the Centiloid methodology. Since the procedure developed by Klunk et al.[11] was originally designed for the PiB tracer and our study used 18F-Florbetapir PET imaging, an inter-tracer calibration was performed based on the method described by Navitsky et al.[12]. Using GAAIN data from 46 subjects who underwent both PiB- and Florbetapir-PET acquisitions, PiB-derived Centiloid values were computed using the previously validated anchor points and regressed against Florbetapir SUVRs to derive a linear transformation that allows Florbetapir SUVRs to be expressed on the Centiloid scale, with the PiB–Florbetapir association satisfying the recommended validation criteria. The resulting conversion equation was subsequently applied to all Florbetapir-PET scans in our cohort.

#### Cognitive assessment

To provide robust proxies of cognitive abilities while limiting the number of statistical comparisons, composite scores were derived for each cognitive domain of interest. For each domain, the raw scores obtained from the individual cognitive tasks were standardized into z-scores using the mean and standard deviation calculated from the randomized controlled trial sample. Domain-specific composite scores were then computed as the unweighted mean of the corresponding standardized scores. To facilitate the interpretation of longitudinal changes, the resulting composite scores were subsequently re-standardized by dividing them by the standard deviation of the baseline data. Note that scores derived from reaction times were reversed before standardization so that higher individual scores and therefore higher total composite scores consistently indicate better performance. The cognitive tasks contributing to each domain-specific composite score are listed below.

##### ***PACC-5 score***

The Preclinical Alzheimer’s Cognitive Composite 5 (PACC-5) is a global cognitive composite score sensitive to the detection and tracking of preclinical AD-related decline[13]. It was computed by averaging the standardized scores of the Mattis Dementia Rating Scale-2 (total score)[14], the Coding subtest (raw score) of the Wechsler Adult Intelligence Scale (WAIS)-IV[15], the Category Fluency (number of correct animals produced in 2 minutes)[16], the Logical Memory test – Story B (delayed recall) of the Wechsler Memory Scale (WMS)-IV[17], and the California Verbal Learning Test (CVLT)-II (delayed free recall)[18].

##### ***Episodic Memory composite score***

The verbal episodic memory composite score was obtained by averaging the standardized scores of the CVLT-II (3 scores: sum of trials 1-5, immediate free recall, and delayed free recall)[18], and the Logical Memory test – Story B of the WMS-IV (2 scores: immediate and delayed recall)[17].

##### ***Executive Functioning composite score***

The executive functioning composite score was computed as the average of the standardized scores of the Stroop (interference index, i.e., interference response time – color naming response time)[17], the Letter Fluency (number of correct words starting with “p” produced in 2 minutes)[17], the Digit Span backward subtest (raw score) of the WAIS-IV[15], and the Trail Making Test (TMT)-B (response time)[16].

##### ***Attention/speed composite score***

The attention/speed composite score was obtained by averaging the standardized scores of the TMT-A (response time)[16], the Stroop (color naming response time)[16], the Digit Span forward subtest (raw score) of the WAIS-IV[15], and the Coding subtest (raw score) of the WAIS-IV[15].

### Supplementary Figures

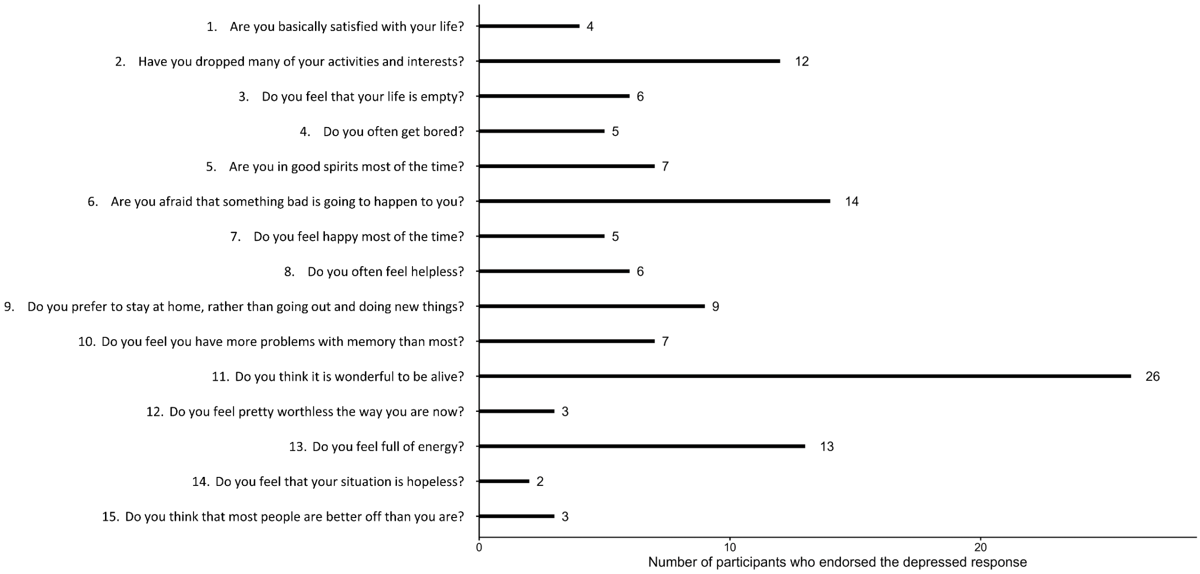



**FIGURE S1. Distribution of depressive symptoms according to the 15-item Geriatric Depression Scale (GDS) items[19]**

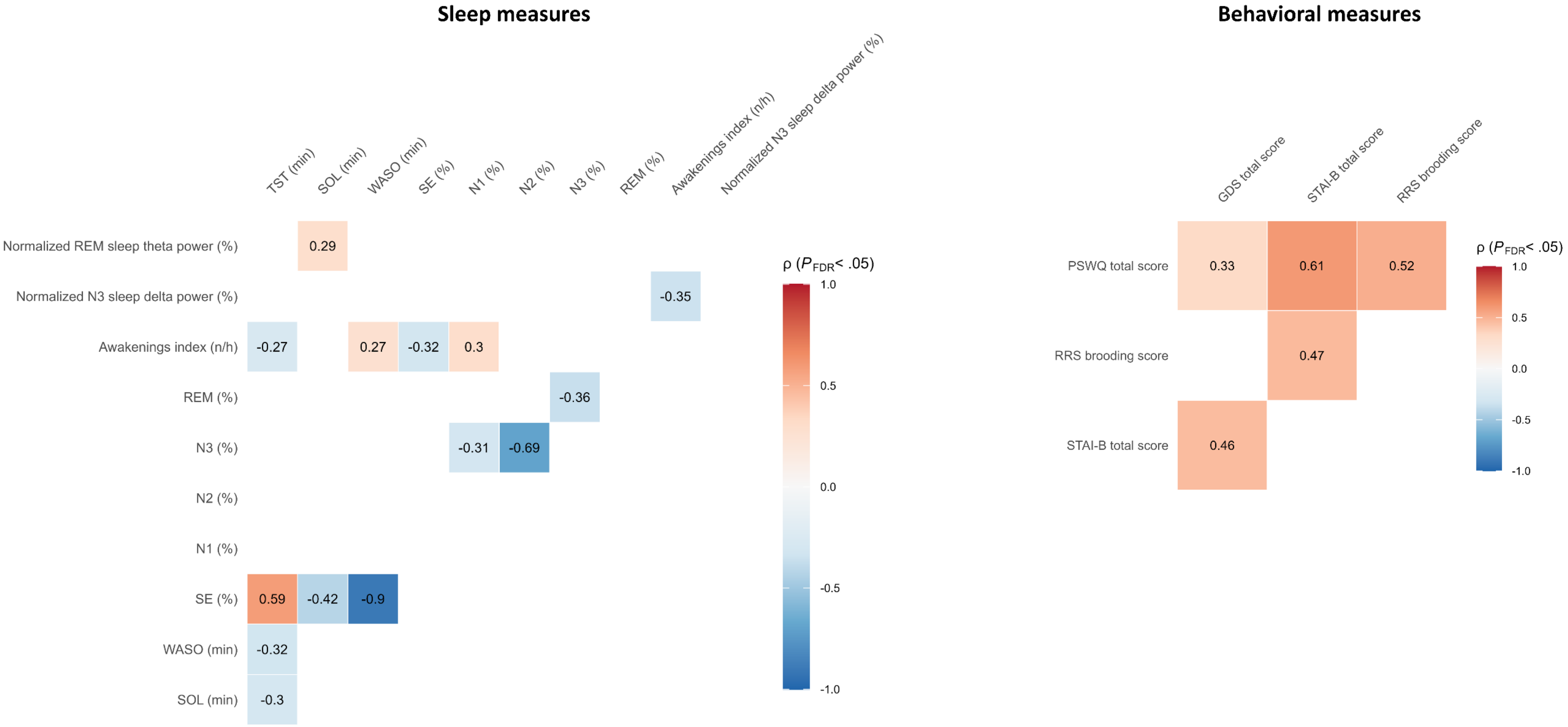


**FIGURE S2. Partial correlation matrices among sleep measures and among behavioral measures (psychoaffective symptoms and RNT).**

Heatmaps show partial Spearman correlation coefficients (ρ) adjusted for age, sex, education, and apnea-hypopnea index, computed using pairwise complete observations. Only correlations significant after Benjamini-Hochberg false discovery rate (FDR) correction (pFDR < .05, applied within each matrix) are displayed, with ρ values indicated in each cell and color-coded.

Abbreviations: GDS, Geriatric Depression Scale; PSWQ, Penn State Worry Questionnaire; REM, rapid eye movement sleep; RRS, Rumination Response Scale; SE, sleep efficiency; SOL, sleep onset latency; STAI-B, Form Y-B of the State-Trait Anxiety Inventory; TST, total sleep time; WASO, wake after sleep onset.

### Supplementary Results

**TABLE S1. Significant associations between sleep parameters and imaging outcomes**

| Sleep parameter | ROI | n | B [95% CI] | Standardized $\beta$ [95% CI] | *p*-value | FDR-corrected | $\Delta R^2$ |
|---|---|---|---|---|---|---|---|
| ***Gray Matter Volume*** | | | | | | | |
| N1 (%) | ACC | 90 | -20.6832 [-33.3954, -8.7415] | -0.35 [-0.54, -0.14] | **.0010** | **.0110** | .12 |
| N2 (%) | Frontal | 90 | -120.6080 [-214.3715, -30.7434] | -0.29 [-0.49, -0.08] | **.0058** | **.0319** | .08 |
| N2 (%) | Precuneus | 90 | -24.3597 [-38.8022, -8.0003] | -0.34 [-0.52, -0.12] | **.0019** | **.0209** | .11 |
| N3 (%) | Frontal | 90 | 130.9272 [54.8707, 209.2480] | 0.35 [0.15, 0.55] | **.0009** | **.0050** | .12 |
| N3 (%) | ACC | 90 | 11.1963 [4.5734, 17.2815] | 0.33 [0.13, 0.52] | **.0018** | **.0066** | .10 |
| N3 (%) | Precuneus | 90 | 25.5940 [11.4212, 39.3593] | 0.41 [0.19, 0.58] | **.0002** | **.0022** | .16 |
| N3 (%) | Amygdala | 90 | 1.0003 [0.1395, 1.9236] | 0.26 [0.04, 0.46] | **.0159** | **.0350** | .06 |
| N3 (%) | Hypothalamus | 90 | 1.2355 [0.3027, 2.0932] | 0.27 [0.06, 0.45] | **.0123** | **.0338** | .07 |
| Normalized N3 sleep delta power | ACC | 87 | 31.5072 [16.2120, 47.9985] | 0.40 [0.22, 0.56] | **.0002** | **.0022** | .16 |
| ***Amyloid Deposition*** | | | | | | | |
| REM (%) | Global | 89 | -0.9763 [-2.2771, 0.5852] | -0.22 [-0.48, 0.13] | **.0485** | | .05 |

NOTE. Main effects of sleep parameters on ROI-based gray matter volume and global amyloid load (Centiloid measure). Regression models were adjusted for age, sex, education, and apnea-hypopnea index. Results in bold indicate $p$-values $< .05$. $\Delta R^2$ represents the proportion of variance in the outcome uniquely explained by the sleep parameter beyond the covariates. Sample sizes vary across models due to missing data.

Abbreviations: ACC, anterior cingulate cortex; CI, confidence interval; FDR, false discovery rate; REM, rapid eye movement; ROI, region of interest.

**TABLE S2. Significant interactions between sleep parameters and psychoaffective symptoms and repetitive negative thinking on imaging outcomes and post-hoc simple-slope analyses**

| Interaction term | ROI | Interaction analyses | | | | | | Post-hoc analyses | | | |
|---|---|---|---|---|---|---|---|---|---|---|---|
| | | n | B [95% CI] | Standardized β [95% CI] | *p*-value | FDR-corrected | $\Delta R^2$ | Group / Level | N | B [95% CI] | *p*-value |
| ***Gray Matter Volume*** | | | | | | | | | | | |
| **Depressive symptoms** | | | | | | | | | | | |
| WASO × DepS status | PCC | 90 | -1.0987 [-1.7935, -0.3611] | -0.61 [-0.95, -0.21] | .0027 | **.0297** | .09 | NoDepS | 41 | 0.5463 [0.0230, 1.1169] | **.0233** |
| | | | | | | | | DepS | 49 | -0.4505 [-0.8900, 0.1109] | .0798 |
| **Brooding** | | | | | | | | | | | |
| REM (%) × Brooding | ACC | 89 | 9.8373 [-0.3581, 14.8387] | 0.32 [-0.01, 0.48] | .0021 | **.0231** | .10 | -1SD | | -17.2196 [-39.2767, 1.5714] | .0810 |
| | | | | | | | | Mean | | 3.3786 [-13.3490, 13.9980] | .7240 |
| | | | | | | | | +1SD | | 23.9768 [-8.4490, 35.4563] | .1230 |
| ***Amyloid Deposition*** | | | | | | | | | | | |
| **Depressive symptoms** | | | | | | | | | | | |
| TST × DepS status | Global | 89 | -0.2202 [-0.3872, -0.0401] | -0.62 [-0.97, -0.15] | **.0042** | - | .09 | NoDepS | 41 | 0.0749 [-0.0281, 0.1889] | .2302 |
| | | | | | | | | DepS | 48 | -0.1356 [-0.2460, 0.0132] | **.0128** |
| REM (%) × DepS status | Global | 89 | -2.6363 [-5.0601, 0.1640] | -0.59 [-0.96, 0.04] | **.0087** | - | .08 | NoDepS | 41 | 0.4055 [-0.6757, 2.1658] | .5721 |
| | | | | | | | | DepS | 48 | -1.9592 [-3.9435, 0.5906] | **.0071** |
| Awakening index × DepS status | Global | 89 | 12.1084 [-2.3045, 24.4730] | 0.70 [-0.17, 1.25] | **.0043** | - | .10 | NoDepS | 41 | -5.2558 [-14.0548, 0.8292] | .0785 |
| | | | | | | | | DepS | 48 | 5.3775 [-5.5915, 14.9571] | .1308 |
| **Brooding** | | | | | | | | | | | |
| TST × Brooding | Global | 88 | -0.0544 [-0.0983, -0.0010] | -0.32 [-0.55, -0.01] | **.0027** | - | .11 | -1SD | | 0.0916 [-0.0120, 0.1972] | .0820 |
| | | | | | | | | Mean | | -0.0230 [-0.0833, 0.0460] | .5230 |
| | | | | | | | | +1SD | | -0.1376 [-0.2582, 0.0126] | .0790 |
| WASO × Brooding | Global | 88 | 0.0531 [-0.0046, 0.1510] | 0.23 [-0.02, 0.59] | **.0451** | - | .05 | -1SD | | -0.1267 [-0.3098, 0.0074] | .0600 |
| | | | | | | | | Mean | | -0.0150 [-0.1082, 0.0908] | .8030 |
| | | | | | | | | +1SD | | 0.0968 [-0.0769, 0.3732] | .2990 |
| SE × Brooding | Global | 88 | -0.3097 [-0.6437, 0.0133] | -0.29 [-0.56, 0.01] | **.0077** | - | .09 | -1SD | | 0.6718 [-0.0599, 1.4510] | .0660 |
| | | | | | | | | Mean | | 0.0196 [-0.4483, 0.4926] | .9270 |

| | | | | | | | | | | |
|---|---|---|---|---|---|---|---|---|---|---|
| | | | | | | | | +1SD | -0.6326 [-1.5942, 0.3089] | .2020 |
| N2 (%) × Brooding | Global | 88 | 0.4072 [0.0624, 0.7786] | 0.32 [0.05, 0.57] | **.0062** | - | .09 | -1SD | -0.8548 [-1.6120, -0.1311] | **.0210** |
| | | | | | | | | Mean | 0.0027 [-0.4828, 0.5068] | .9750 |
| | | | | | | | | +1SD | 0.8602 [-0.1435, 1.9435] | .1040 |
| REM (%) × Brooding | Global | 88 | -0.6405 [-1.0393, 0.5232] | -0.30 [-0.48, 0.27] | **.0087** | - | .09 | -1SD | 0.7499 [-0.9324, 1.9841] | .3950 |
| | | | | | | | | Mean | -0.5988 [-1.4420, 0.7237] | .3330 |
| | | | | | | | | +1SD | -1.9476 [-3.2961, 1.6217] | .2370 |
| Awakening index × Brooding | Global | 88 | 2.3794 [-0.9115, 4.0796] | 0.29 [-0.12, 0.49] | **.0099** | - | .10 | -1SD | -5.6107 [-10.5915, -0.7389] | **.0190** |
| | | | | | | | | Mean | -0.5999 [-5.7250, 3.2918] | .6500 |
| | | | | | | | | +1SD | 4.4109 [-6.4124, 10.4786] | .5480 |
| Normalized N3 sleep delta power × Brooding | Global | 85 | -0.6678 [-1.3804, 0.5034] | -0.26 [-0.52, 0.21] | **.0421** | - | .05 | -1SD | 0.9132 [-1.0385, 2.5871] | .4820 |
| | | | | | | | | Mean | -0.4982 [-1.4234, 0.6838] | .5110 |
| | | | | | | | | +1SD | -1.9096 [-3.7785, 1.5337] | .4320 |

NOTE. Results of significant sleep parameters × depressive symptoms (DepS status) or brooding (RRS-brooding score) interactions on ROI-based gray matter volume and global amyloid load (Centiloid measure). Interaction models were adjusted for age, sex, education, and apnea-hypopnea index, as well as anxiety symptoms (STAI-B score) for models involving DepS status. Post-hoc simple-slope models were adjusted for the same covariates. Results in bold indicate *p*-values < .05. $\Delta R^2$ represents the proportion of variance in the outcome uniquely explained by the interaction term. Sample sizes vary across models due to missing data.

Abbreviations: ACC, anterior cingulate cortex; CI, confidence interval; DepS, subclinical depressive symptoms; FDR, false discovery rate; PCC, posterior cingulate cortex; REM, rapid eye movement; RRS, Rumination Response Scale; ROI, region of interest; SD, standard deviation; SE, sleep efficiency; STAI-B, Form Y-B of the State-Trait Anxiety Inventory; TST, total sleep time; WASO, wake after sleep onset.

**TABLE S3. Sensitivity interaction models between sleep parameters and psychoaffective symptoms and repetitive negative thinking on imaging outcomes, with additional covariate adjustment**

| Interaction term | ROI | Additional covariate | n | $n_{NoDepS}$ | $n_{DepS}$ | Standardized β [95% CI] | *p*-value |
|---|---|---|---|---|---|---|---|
| ***Gray Matter Volume*** | | | | | | | |
| **Depressive symptoms** | | | | | | | |
| WASO × DepS status | PCC | Worry | 90 | 41 | 49 | -0.64 [-0.96, -0.24] | **.0020** |
| **Brooding** | | | | | | | |
| REM (%) × Brooding | ACC | Anxiety symptoms | 89 | | | 0.32 [-0.01, 0.48] | **.0021** |
| | | Worry | | | | 0.32 [-0.02, 0.48] | **.0023** |
| ***Amyloid Deposition*** | | | | | | | |
| **Depressive symptoms** | | | | | | | |
| TST × DepS status | Global | Worry | 89 | 41 | 48 | -0.53 [-0.86, -0.12] | **.0144** |
| | Frontal | Worry | 89 | 41 | 48 | -0.56 [-0.92, -0.09] | **.0124** |
| | PCC | Worry | 89 | 41 | 48 | -0.64 [-0.98, -0.25] | **.0016** |
| | Precuneus | Worry | 89 | 41 | 48 | -0.63 [-0.95, -0.28] | **.0030** |
| | HPC | Worry | 89 | 41 | 48 | -0.59 [-1.00, -0.15] | **.0050** |
| | ERC | Worry | 85 | 37 | 48 | -0.68 [-1.05, -0.27] | **.0020** |
| | PRC | Worry | 89 | 41 | 48 | -0.49 [-0.85, 0.01] | **.0238** |
| | PHC | Worry | 89 | 41 | 48 | -0.64 [-1.02, -0.15] | **.0029** |
| REM (%) × DepS status | Global | Worry | 89 | 41 | 48 | -0.53 [-0.91, 0.00] | **.0143** |
| | Frontal | Worry | 89 | 41 | 48 | -0.48 [-0.87, 0.16] | **.0300** |
| | PCC | Worry | 85 | 37 | 48 | -0.53 [-0.97, 0.01] | **.0189** |
| | Precuneus | Worry | 89 | 41 | 48 | -0.50 [-0.89, 0.13] | **.0185** |
| | PRC | Worry | 89 | 41 | 48 | -0.56 [-0.95, 0.06] | **.0100** |
| Awakening index × DepS status | Global | Worry | 89 | 41 | 48 | 0.57 [-0.07, 1.02] | **.0142** |
| | Frontal | Worry | 89 | 41 | 48 | 0.75 [0.00, 1.23] | **.0018** |
| | PCC | Worry | 89 | 41 | 48 | 0.53 [0.02, 0.98] | **.0154** |
| | Precuneus | Worry | 89 | 41 | 48 | 0.61 [0.00, 1.05] | **.0074** |
| | ERC | Worry | 85 | 37 | 48 | 0.59 [-0.07, 1.08] | **.0122** |
| | PRC | Worry | 89 | 41 | 48 | 0.70 [-0.07, 1.16] | **.0043** |
| | PHC | Worry | 89 | 41 | 48 | 0.69 [-0.18, 1.24] | **.0039** |

| | | | | | |
|---|---|---|---|---|---|
| **Brooding** | | | | | |
| TST × Brooding | Global | Anxiety symptoms | 88 | -0.32 [-0.55, 0.00] | **.0036** |
| | | Worry | 88 | -0.33 [-0.55, -0.01] | **.0023** |
| | Frontal | Anxiety symptoms | 88 | -0.36 [-0.57, -0.08] | **.0011** |
| | | Worry | 88 | -0.37 [-0.57, -0.10] | **.0008** |
| | ACC | Anxiety symptoms | 88 | -0.26 [-0.47, -0.05] | **.0205** |
| | | Worry | 88 | -0.28 [-0.47, -0.05] | **.0142** |
| | PCC | Anxiety symptoms | 88 | -0.33 [-0.49, -0.13] | **.0017** |
| | | Worry | 88 | -0.33 [-0.49, -0.13] | **.0014** |
| | Precuneus | Anxiety symptoms | 88 | -0.36 [-0.54, -0.12] | **.0006** |
| | | Worry | 88 | -0.37 [-0.54, -0.13] | **.0005** |
| WASO × Brooding | Global | Anxiety symptoms | 88 | 0.22 [-0.03, 0.60] | .0562 |
| | | Worry | 88 | 0.23 [-0.03, 0.60] | **.0443** |
| N2 (%) × Brooding | Global | Anxiety symptoms | 88 | 0.32 [0.06, 0.58] | **.0046** |
| | | Worry | 88 | 0.32 [0.05, 0.57] | **.0067** |
| | Frontal | Anxiety symptoms | 88 | 0.28 [0.01, 0.55] | **.0150** |
| | | Worry | 88 | 0.27 [0.01, 0.55] | **.0165** |
| | ACC | Anxiety symptoms | 88 | 0.25 [0.05, 0.50] | **.0339** |
| | | Worry | 88 | 0.25 [0.04, 0.50] | **.0324** |
| | PCC | Anxiety symptoms | 88 | 0.25 [0.03, 0.49] | **.0294** |
| | | Worry | 88 | 0.25 [0.03, 0.50] | **.0270** |
| | Precuneus | Anxiety symptoms | 88 | 0.29 [0.05, 0.56] | **.0140** |
| | | Worry | 88 | 0.28 [0.05, 0.55] | **.0157** |
| | PRC | Anxiety symptoms | 84 | 0.32 [0.13, 0.54] | **.0062** |
| | | Worry | 84 | 0.31 [0.11, 0.54] | **.0069** |
| | PHC | Anxiety symptoms | 88 | 0.28 [0.07, 0.50] | **.0131** |
| | | Worry | 88 | 0.28 [0.06, 0.50] | **.0115** |
| REM (%) × Brooding | Global | Anxiety symptoms | 88 | -0.30 [-0.48, 0.27] | **.0074** |
| | | Worry | 88 | -0.30 [-0.48, 0.30] | **.0097** |
| | Frontal | Anxiety symptoms | 88 | -0.33 [-0.52, 0.24] | **.0039** |
| | | Worry | 88 | -0.32 [-0.51, 0.27] | **.0054** |
| | Precuneus | Anxiety symptoms | 88 | -0.30 [-0.48, 0.26] | **.0073** |

| | | | | | |
|---|---|---|---|---|---|
| | | Worry | 88 | -0.29 [-0.47, 0.29] | **.0090** |
| SE × Brooding | Global | Anxiety symptoms | 88 | -0.28 [-0.56, 0.02] | **.0099** |
| | | Worry | 88 | -0.29 [-0.56, 0.02] | **.0066** |
| | Frontal | Anxiety symptoms | 88 | -0.28 [-0.56, 0.02] | **.0100** |
| | | Worry | 88 | -0.29 [-0.56, 0.00] | **.0071** |
| | PCC | Anxiety symptoms | 88 | -0.25 [-0.48, -0.02] | **.0162** |
| | | Worry | 88 | -0.25 [-0.47, -0.02] | **.0158** |
| | Precuneus | Anxiety symptoms | 88 | -0.31 [-0.55, -0.04] | **.0044** |
| | | Worry | 88 | -0.31 [-0.55, -0.05] | **.0036** |
| Awakening index × Brooding | Global | Anxiety symptoms | 88 | 0.29 [-0.11, 0.50] | **.0085** |
| | | Worry | 88 | 0.30 [-0.12, 0.50] | **.0090** |
| | Frontal | Anxiety symptoms | 88 | 0.35 [0.00, 0.54] | **.0020** |
| | | Worry | 88 | 0.36 [0.00, 0.55] | **.0023** |
| | ACC | Anxiety symptoms | 88 | 0.26 [-0.01, 0.46] | **.0191** |
| | | Worry | 88 | 0.27 [0.00, 0.48] | **.0150** |
| | PCC | Anxiety symptoms | 88 | 0.27 [0.00, 0.44] | **.0116** |
| | | Worry | 88 | 0.28 [0.00, 0.45] | **.0092** |
| | Precuneus | Anxiety symptoms | 88 | 0.34 [0.03, 0.52] | **.0018** |
| | | Worry | 88 | 0.34 [0.02, 0.53] | **.0019** |
| | ERC | Anxiety symptoms | 88 | 0.19 [-0.09, 0.34] | **.0397** |
| | | Worry | 88 | 0.20 [-0.07, 0.36] | **.0254** |
| | PRC | Anxiety symptoms | 84 | 0.23 [-0.03, 0.39] | **.0258** |
| | | Worry | 84 | 0.24 [-0.04, 0.40] | **.0198** |
| | PHC | Anxiety symptoms | 88 | 0.23 [-0.04, 0.40] | **.0242** |
| | | Worry | 88 | 0.24 [-0.03, 0.42] | **.0173** |
| Normalized N3 sleep delta power × Brooding | Global | Anxiety symptoms | 85 | -0.27 [-0.53, 0.20] | **.0367** |
| | | Worry | 85 | -0.25 [-0.52, 0.21] | **.0455** |

NOTE. Results of sensitivity analyses re-estimating the sleep parameter × depressive symptoms (DepS status) or brooding (RRS-brooding score) interactions on imaging outcomes that were significant in the primary and secondary analyses (Tables S2 and S5). Interaction models were adjusted for age, sex, education, apnea-hypopnea index. Models involving DepS status were additionally adjusted for anxiety symptoms (STAI-B score), as in the primary analyses, and, for the present sensitivity analyses, for worry (PSWQ score). Models involving brooding were additionally adjusted for anxiety symptoms (STAI-B score) or worry (PSWQ score), separately. Results in bold indicate p-values $< .05$. Sample sizes vary across models due to missing data.

Abbreviations: ACC, anterior cingulate cortex; CI, confidence interval; DepS, subclinical depressive symptoms; ERC, entorhinal cortex; FDR, false discovery rate; HPC, hippocampus; OSA, obstructive sleep apnea; PCC, posterior cingulate cortex; PHC, parahippocampal cortex; PRC, perirhinal cortex; REM, rapid eye movement; ROI, region of interest; RRS, Rumination Response Scale; SE, sleep efficiency; STAI-B, Form Y-B of the State-Trait Anxiety Inventory; TST, total sleep time; WASO, wake after sleep onset.

**TABLE S4. Sensitivity interaction models between sleep parameters and psychoaffective symptoms and repetitive negative thinking on imaging outcomes, including participants with severe OSA**

| Interaction term | ROI | n | $n_{NoDepS}$ | $n_{DepS}$ | Standardized β [95% CI] | *p*-value |
|---|---|---|---|---|---|---|
| ***Gray Matter Volume*** | | | | | | |
| **Depressive symptoms** | | | | | | |
| WASO × DepS status | PCC | 126 | 55 | 71 | -0.57 [-0.85, -0.27] | **.0029** |
| **Brooding** | | | | | | |
| REM (%) × Brooding | ACC | 125 | | | 0.12 [-0.13, 0.35] | .1926 |
| ***Amyloid Deposition*** | | | | | | |
| **Depressive symptoms** | | | | | | |
| TST × DepS status | Global | 125 | 55 | 70 | -0.54 [-0.82, -0.21] | **.0060** |
| | Frontal | 125 | 55 | 70 | -0.41 [-0.69, -0.10] | **.0353** |
| | PCC | 125 | 55 | 70 | -0.38 [-0.66, -0.09] | **.0496** |
| | Precuneus | 125 | 55 | 70 | -0.39 [-0.67, -0.06] | **.0459** |
| | HPC | 125 | 55 | 70 | -0.62 [-0.95, -0.24] | **.0022** |
| | ERC | 125 | 55 | 70 | -0.49 [-0.80, -0.15] | **.0101** |
| | PRC | 121 | 51 | 70 | -0.48 [-0.79, -0.15] | **.0189** |
| | PHC | 125 | 55 | 70 | -0.49 [-0.77, -0.19] | **.0126** |
| REM (%) × DepS status | Global | 125 | 55 | 70 | -0.15 [-0.58, 0.29] | .4284 |
| | Frontal | 125 | 55 | 70 | -0.09 [-0.49, 0.33] | .6464 |
| | PCC | 125 | 55 | 70 | -0.12 [-0.51, 0.28] | .5191 |
| | Precuneus | 125 | 55 | 70 | -0.13 [-0.52, 0.31] | .4940 |
| | PRC | 121 | 51 | 70 | -0.20 [-0.65, 0.24] | .2733 |
| Awakening index × DepS status | Global | 125 | 55 | 70 | 0.44 [0.00, 0.89] | **.0207** |
| | Frontal | 125 | 55 | 70 | 0.35 [-0.12, 0.82] | **.0653** |
| | PCC | 125 | 55 | 70 | 0.27 [-0.18, 0.74] | .1501 |
| | Precuneus | 125 | 55 | 70 | 0.40 [-0.04, 0.83] | **.0332** |
| | ERC | 125 | 55 | 70 | 0.18 [-0.24, 0.64] | .3422 |
| | PRC | 121 | 51 | 70 | 0.36 [-0.08, 0.86] | .0570 |
| | PHC | 125 | 55 | 70 | 0.40 [-0.01, 0.84] | **.0336** |

| | | | | |
|---|---|---|---|---|
| **Brooding** | | | | |
| TST × Brooding | Global | 124 | -0.22 [-0.44, 0.06] | **.0231** |
| | Frontal | 124 | -0.23 [-0.44, 0.03] | **.0229** |
| | ACC | 124 | -0.14 [-0.32, 0.07] | .1497 |
| | PCC | 124 | -0.25 [-0.41, -0.06] | **.0141** |
| | Precuneus | 124 | -0.24 [-0.43, 0.01] | **.0146** |
| WASO × Brooding | Global | 124 | 0.15 [-0.02, 0.38] | .1030 |
| N2 (%) × Brooding | Global | 124 | 0.21 [-0.04, 0.46] | **.0385** |
| | Frontal | 124 | 0.19 [-0.06, 0.44] | .0650 |
| | ACC | 124 | 0.14 [-0.06, 0.35] | .1622 |
| | PCC | 124 | 0.16 [-0.07, 0.40] | .1175 |
| | Precuneus | 124 | 0.19 [-0.05, 0.44] | .0624 |
| | PRC | 120 | 0.23 [0.04, 0.44] | **.0290** |
| | PHC | 124 | 0.15 [-0.08, 0.37] | .1386 |
| REM (%) × Brooding | Global | 124 | -0.14 [-0.41, 0.16] | .1401 |
| | Frontal | 124 | -0.18 [-0.44, 0.11] | .0707 |
| | Precuneus | 124 | -0.15 [-0.41, 0.15] | .1165 |
| SE × Brooding | Global | 124 | -0.18 [-0.40, 0.01] | **.0409** |
| | Frontal | 124 | -0.15 [-0.36, 0.04] | .0879 |
| | PCC | 124 | -0.17 [-0.34, -0.01] | .0605 |
| | Precuneus | 124 | -0.18 [-0.39, 0.00] | .0439 |
| Awakening index × Brooding | Global | 124 | 0.22 [-0.14, 0.48] | .0513 |
| | Frontal | 124 | 0.31 [-0.03, 0.54] | **.0067** |
| | ACC | 124 | 0.27 [0.01, 0.48] | **.0190** |
| | PCC | 124 | 0.26 [-0.01, 0.46] | **.0195** |
| | Precuneus | 124 | 0.29 [-0.02, 0.52] | **.0091** |
| | ERC | 124 | 0.13 [-0.17, 0.35] | .2216 |
| | PRC | 120 | 0.20 [-0.09, 0.42] | .0837 |
| | PHC | 124 | 0.20 [-0.11, 0.42] | .0675 |
| Normalized N3 sleep delta power × Brooding | Global | 118 | -0.29 [-0.52, 0.04] | **.0081** |

NOTE. Results of sensitivity analyses re-estimating, in the full sample including participants with severe OSA, the sleep parameter × depressive symptoms (DepS status) or brooding (RRS-brooding score) interactions on imaging outcomes that were significant in the primary and secondary analyses (Tables S2 and

S5). Interaction models were adjusted for age, sex, education, apnea-hypopnea index, as well as anxiety symptoms (STAI-B score) for models involving DepS status. Results in bold indicate p-values $< .05$. Sample sizes vary across models due to missing data.

Abbreviations: ACC, anterior cingulate cortex; CI, confidence interval; DepS, subclinical depressive symptoms; ERC, entorhinal cortex; FDR, false discovery rate; HPC, hippocampus; OSA, obstructive sleep apnea; PCC, posterior cingulate cortex; PHC, parahippocampal cortex; PRC, perirhinal cortex; REM, rapid eye movement; ROI, region of interest; RRS, Rumination Response Scale; SE, sleep efficiency; STAI-B, Form Y-B of the State-Trait Anxiety Inventory; TST, total sleep time; WASO, wake after sleep onset.

### TABLE S5. Significant interactions between sleep parameters and psychoaffective symptoms and repetitive negative thinking on ROI-based amyloid load and post-hoc simple-slope analyses

| Interaction term | ROI | Interaction analyses | | | | | | Post-hoc analyses | | | |
|---|---|---|---|---|---|---|---|---|---|---|---|
| | | n | B [95% CI] | Standardized $\beta$ [95% CI] | $p$-value | FDR-corrected | $\Delta R^2$ | Group / Level | N | B [95% CI] | $p$-value |
| **Depressive symptoms** | | | | | | | | | | | |
| TST × DepS status | Frontal | 89 | -0.0016 [-0.0031, -0.0002] | -0.54 [-0.88, -0.08] | **.0159** | **.0212** | .07 | NoDepS | 41 | 0.0006 [-0.0002, 0.0015] | .2839 |
| | | | | | | | | DepS | 48 | -0.0010 [-0.0019, 0.0002] | **.0376** |
| | PCC | 89 | -0.0021 [-0.0038, -0.0004] | -0.52 [-0.84, -0.12] | **.0144** | **.0212** | .06 | NoDepS | 41 | 0.0008 [-0.0001, 0.0019] | .2188 |
| | | | | | | | | DepS | 48 | -0.0013 [-0.0024, 0.0001] | **.0280** |
| | Precuneus | 89 | -0.0017 [-0.0033, 0.0000] | -0.48 [-0.82, 0.01] | **.0275** | **.0314** | .05 | NoDepS | 41 | 0.0004 [-0.0005, 0.0015] | .4617 |
| | | | | | | | | DepS | 48 | -0.0013 [-0.0023, 0.0002] | **.0171** |
| | HPC | 89 | -0.0006 [-0.0010, -0.0002] | -0.58 [-0.94, -0.16] | **.0058** | **.0116** | .08 | NoDepS | 41 | 0.0002 [-0.0002, 0.0006] | .2524 |
| | | | | | | | | DepS | 48 | -0.0003 [-0.0006, 0.0000] | **.0272** |
| | ERC | 89 | -0.0013 [-0.0020, -0.0005] | -0.63 [-0.95, -0.27] | **.0020** | **.0116** | .09 | NoDepS | 41 | 0.0005 [0.0000, 0.0013] | .0628 |
| | | | | | | | | DepS | 48 | -0.0007 [-0.0012, 0.0000] | **.0202** |
| | PRC | 85 | -0.0013 [-0.0022, -0.0004] | -0.66 [-1.01, -0.24] | **.0033** | **.0116** | .10 | NoDepS | 37 | 0.0006 [0.0000, 0.0013] | .1123 |
| | | | | | | | | DepS | 48 | -0.0008 [-0.0013, 0.0000] | **.0106** |
| | PHC | 89 | -0.0011 [-0.0019, -0.0004] | -0.60 [-0.90, -0.26] | **.0049** | **.0116** | .08 | NoDepS | 41 | 0.0003 [-0.0002, 0.0010] | .3505 |
| | | | | | | | | DepS | 48 | -0.0007 [-0.0012, -0.0002] | **.0064** |
| REM (%) × DepS status | Frontal | 89 | -0.0193 [-0.0394, 0.0044] | -0.50 [-0.88, 0.15] | **0.0232** | **.0464** | .06 | NoDepS | 41 | 0.0023 [-0.0055, 0.0182] | .6812 |
| | | | | | | | | DepS | 48 | -0.0141 [-0.0298, 0.0072] | **.0208** |
| | PCC | 89 | -0.0273 [-0.0529, 0.0002] | -0.54 [-0.91, 0.00] | **.0133** | **.0464** | .07 | NoDepS | 41 | 0.0052 [-0.0040, 0.0265] | .4918 |
| | | | | | | | | DepS | 48 | -0.0194 [-0.0375, 0.0051] | **.0151** |
| | Precuneus | 89 | -0.0230 [-0.0458, 0.0042] | -0.53 [-0.90, 0.12] | **.0143** | **.0464** | .06 | NoDepS | 41 | 0.0013 [-0.0072, 0.0200] | .8424 |
| | | | | | | | | DepS | 48 | -0.0194 [-0.0362, 0.0053] | **.0073** |
| | PRC | 85 | -0.0141 [-0.0296, 0.0005] | -0.54 [-1.00, 0.02] | **.0224** | **.0464** | .06 | NoDepS | 37 | 0.0056 [-0.0030, 0.0179] | .2661 |
| | | | | | | | | DepS | 48 | -0.0085 [-0.0191, 0.0051] | **.0330** |
| Awakening index × DepS status | Frontal | 89 | 0.1125 [-0.0007, 0.2100] | 0.76 [0.00, 1.25] | **.0017** | **.0136** | .11 | NoDepS | 41 | -0.0532 [-0.1213, -0.0119] | **.0260** |
| | | | | | | | | DepS | 48 | 0.0445 [-0.0478, 0.1254] | .1361 |
| | PCC | 89 | 0.1116 [-0.0110, 0.2243] | 0.57 [-0.07, 1.02] | **.0138** | **.0204** | .06 | NoDepS | 41 | -0.0533 [-0.1392, -0.0012] | .0954 |
| | | | | | | | | DepS | 48 | 0.0440 [-0.0496, 0.1249] | .2535 |

| | | | | | | | | | | | |
|---|---|---|---|---|---|---|---|---|---|---|---|
| | Precuneus | 89 | 0.1198 [-0.0075, 0.2238] | 0.71 [-0.06, 1.18] | **.0041** | **.0164** | .10 | NoDepS | 41 | -0.0517 [-0.1225, -0.0075] | .0572 |
| | | | | | | | | DepS | 48 | 0.0561 [-0.0402, 0.1440] | .1062 |
| | ERC | 89 | 0.0533 [0.0029, 0.0997] | 0.54 [0.03, 0.99] | **.0153** | **.0204** | .06 | NoDepS | 41 | -0.0132 [-0.0470, 0.0179] | .3488 |
| | | | | | | | | DepS | 48 | 0.0292 [-0.0197, 0.0673] | .1084 |
| | PRC | 85 | 0.0614 [-0.0034, 0.1198] | 0.62 [-0.04, 1.11] | **.0123** | **.0204** | .07 | NoDepS | 37 | -0.0275 [-0.0754, 0.0102] | .1495 |
| | | | | | | | | DepS | 48 | 0.0280 [-0.0201, 0.0707] | .1462 |
| | PHC | 89 | 0.0566 [0.0002, 0.1077] | 0.62 [0.00, 1.07] | **.0099** | **.0204** | .08 | NoDepS | 41 | -0.0225 [-0.0607, 0.0059] | .1595 |
| | | | | | | | | DepS | 48 | 0.0200 [-0.0267, 0.0604] | .2432 |
| **Brooding** | | | | | | | | | | | |
| TST × Brooding | Frontal | 88 | -0.0005 [-0.0009, -0.0001] | -0.36 [-0.56, -0.09] | **.0008** | **.0032** | .14 | -1SD | | 0.0010 [0.0002, 0.0019] | **.0140** |
| | | | | | | | | Mean | | -0.0001 [-0.0006, 0.0005] | .7740 |
| | | | | | | | | +1SD | | -0.0012 [-0.0022, 0.0000] | .0500 |
| | ACC | 88 | -0.0004 [-0.0006, -0.0001] | -0.26 [-0.46, -0.05] | **.0205** | **.0410** | .07 | -1SD | | 0.0010 [0.0002, 0.0018] | **.0120** |
| | | | | | | | | Mean | | 0.0001 [-0.0004, 0.0007] | .5230 |
| | | | | | | | | +1SD | | -0.0007 [-0.0013, 0.0002] | .1280 |
| | PCC | 88 | -0.0006 [-0.0010, -0.0002] | -0.32 [-0.48, -0.13] | **.0026** | **.0069** | .11 | -1SD | | 0.0012 [0.0003, 0.0022] | **.0120** |
| | | | | | | | | Mean | | -0.0001 [-0.0009, 0.0006] | .7650 |
| | | | | | | | | +1SD | | -0.0014 [-0.0026, -0.0002] | **.0210** |
| | Precuneus | 88 | -0.0006 [-0.0010, -0.0002] | -0.36 [-0.53, -0.13] | **.0004** | **.0032** | .14 | -1SD | | 0.0010 [0.0001, 0.0019] | **.0210** |
| | | | | | | | | Mean | | -0.0003 [-0.0009, 0.0004] | .4490 |
| | | | | | | | | +1SD | | -0.0015 [-0.0027, -0.0002] | **.0120** |
| SE × Brooding | Frontal | 88 | -0.0026 [-0.0055, 0.0000] | -0.29 [-0.55, 0.00] | **.0082** | **.0328** | .09 | -1SD | | 0.0062 [0.0001, 0.0124] | **.0480** |
| | | | | | | | | Mean | | 0.0006 [-0.0032, 0.0043] | .7430 |
| | | | | | | | | +1SD | | -0.0049 [-0.0128, 0.0029] | .2560 |
| | ACC | 88 | -0.0030 [-0.0060, -0.0003] | -0.25 [-0.47, -0.02] | **.0182** | **.0485** | .06 | -1SD | | 0.0066 [0.0005, 0.0126] | **.0320** |
| | | | | | | | | Mean | | 0.0002 [-0.0047, 0.0046] | .9460 |
| | | | | | | | | +1SD | | -0.0061 [-0.0156, 0.0025] | .1520 |
| | Precuneus | 88 | -0.0032 [-0.0062, -0.0005] | -0.31 [-0.55, -0.06] | **.0037** | **.0296** | .10 | -1SD | | 0.0070 [0.0007, 0.0137] | **.0230** |
| | | | | | | | | Mean | | 0.0001 [-0.0044, 0.0042] | .9450 |
| | | | | | | | | +1SD | | -0.0067 [-0.0155, 0.0017] | .1170 |

| | | | | | | | | | | |
|---|---|---|---|---|---|---|---|---|---|---|
| N2 (%) × Brooding | Frontal | 88 | 0.0030 [0.0001, 0.0063] | 0.27 [0.01, 0.55] | **.0165** | **.0330** | .07 | -1SD | -0.0056 [-0.0121, 0.0004] | .0680 |
| | | | | | | | | Mean | 0.0008 [-0.0031, 0.0053] | .7670 |
| | | | | | | | | +1SD | 0.0071 [-0.0014, 0.0168] | .1430 |
| | ACC | 88 | 0.0027 [0.0005, 0.0053] | 0.24 [0.05, 0.50] | **.0338** | **.0451** | .06 | -1SD | -0.0060 [-0.0122, -0.0002] | **.0450** |
| | | | | | | | | Mean | -0.0002 [-0.0042, 0.0038] | .8910 |
| | | | | | | | | +1SD | 0.0056 [-0.0005, 0.0124] | .0770 |
| | PCC | 88 | 0.0036 [0.0004, 0.0069] | 0.25 [0.03, 0.50] | **.0276** | **.0442** | .06 | -1SD | -0.0070 [-0.0140, -0.0007] | **.0260** |
| | | | | | | | | Mean | 0.0006 [-0.0035, 0.0050] | .8190 |
| | | | | | | | | +1SD | 0.0081 [-0.0006, 0.0173] | .0690 |
| | Precuneus | 88 | 0.0035 [0.0005, 0.0070] | 0.28 [0.05, 0.56] | **.0153** | **.0330** | .07 | -1SD | -0.0080 [-0.0150, -0.0020] | **.0100** |
| | | | | | | | | Mean | -0.0006 [-0.0047, 0.0043] | .7670 |
| | | | | | | | | +1SD | 0.0068 [-0.0017, 0.0176] | .1840 |
| | PRC | 84 | 0.0022 [0.0009, 0.0037] | 0.31 [0.12, 0.53] | **.0074** | **.0330** | .09 | -1SD | -0.0044 [-0.0078, -0.0012] | **.0120** |
| | | | | | | | | Mean | 0.0003 [-0.0021, 0.0029] | .8760 |
| | | | | | | | | +1SD | 0.0049 [0.0008, 0.0094] | **.0200** |
| | PHC | 88 | 0.0019 [0.0005, 0.0034] | 0.28 [0.07, 0.50] | **.0129** | **.0330** | .07 | -1SD | -0.0045 [-0.0080, -0.0012] | **.0100** |
| | | | | | | | | Mean | -0.0006 [-0.0029, 0.0019] | .6290 |
| | | | | | | | | +1SD | 0.0034 [-0.0007, 0.0078] | .1030 |
| REM (%) × Brooding | Frontal | 88 | -0.0060 [-0.0096, 0.0038] | -0.33 [-0.52, 0.24] | **.0043** | **.0312** | .11 | -1SD | 0.0074 [-0.0063, 0.0189] | .3060 |
| | | | | | | | | Mean | -0.0051 [-0.0121, 0.0062] | .3490 |
| | | | | | | | | +1SD | -0.0177 [-0.0289, 0.0123] | .2130 |
| | Precuneus | 88 | -0.0061 [-0.0103, 0.0048] | -0.29 [-0.47, 0.27] | **.0078** | **.0312** | .09 | -1SD | 0.0043 [-0.0092, 0.0162] | .5240 |
| | | | | | | | | Mean | -0.0085 [-0.0164, 0.0042] | .1800 |
| | | | | | | | | +1SD | -0.0214 [-0.0348, 0.0130] | .1860 |
| Awakening index × Brooding | Frontal | 88 | 0.0245 [-0.0006, 0.0373] | 0.35 [-0.01, 0.53] | **.0025** | **.0100** | .15 | -1SD | -0.0609 [-0.0978, -0.0235] | **<.001** |
| | | | | | | | | Mean | -0.0094 [-0.0499, 0.0191] | .4460 |
| | | | | | | | | +1SD | 0.0422 [-0.0415, 0.0874] | .4460 |
| | ACC | 88 | 0.0182 [-0.0008, 0.0297] | 0.25 [-0.01, 0.46] | **.0196** | **.0372** | .08 | -1SD | -0.0587 [-0.1028, -0.0204] | **.0030** |
| | | | | | | | | Mean | -0.0203 [-0.0597, 0.0067] | .1340 |
| | | | | | | | | +1SD | 0.0180 [-0.0472, 0.0513] | .5930 |

| | | | | | | | | | |
|---|---|---|---|---|---|---|---|---|---|
| PCC | 88 | 0.0248 [-0.0001, 0.0396] | 0.27 [0.00, 0.44] | **.0108** | **.0288** | .09 | -1SD | -0.0640 [-0.1174, -0.0177] | **.0050** |
| | | | | | | | Mean | -0.0118 [-0.0567, 0.0216] | .4390 |
| | | | | | | | +1SD | 0.0405 [-0.0355, 0.0827] | .2990 |
| Precuneus | 88 | 0.0270 [0.0014, 0.0405] | 0.34 [0.02, 0.51] | **.0021** | **.0100** | .14 | -1SD | -0.0629 [-0.1066, -0.0221] | **.0010** |
| | | | | | | | Mean | -0.0061 [-0.0473, 0.0250] | .5950 |
| | | | | | | | +1SD | 0.0507 [-0.0334, 0.0943] | .2630 |
| ERC | 88 | 0.0083 [-0.0033, 0.0148] | 0.19 [-0.07, 0.34] | **.0353** | **.0403** | .04 | -1SD | -0.0126 [-0.0352, 0.0083] | .2250 |
| | | | | | | | Mean | 0.0049 [-0.0191, 0.0239] | .7680 |
| | | | | | | | +1SD | 0.0225 [-0.0201, 0.0470] | .3070 |
| PRC | 84 | 0.0106 [-0.0019, 0.0174] | 0.23 [-0.04, 0.39] | **.0279** | **.0372** | .06 | -1SD | -0.0236 [-0.0490, -0.0008] | **.0440** |
| | | | | | | | Mean | -0.0011 [-0.0256, 0.0177] | .8580 |
| | | | | | | | +1SD | 0.0215 [-0.0233, 0.0456] | .3150 |
| PHC | 88 | 0.0098 [-0.0020, 0.0164] | 0.23 [-0.04, 0.40] | **.0234** | **.0372** | .06 | -1SD | -0.0225 [-0.0462, 0.0007] | .0590 |
| | | | | | | | Mean | -0.0019 [-0.0224, 0.0164] | .7310 |
| | | | | | | | +1SD | 0.0187 [-0.0206, 0.0394] | .3420 |

NOTE. Results of significant sleep parameters × depressive symptoms (DepS status) or brooding (RRS-brooding score) interactions on ROI-based amyloid SUVR (secondary analyses). Interaction models were adjusted for age, sex, education, and apnea-hypopnea index, as well as anxiety symptoms (STAI-B score) for models involving DepS status. Post-hoc simple-slope models were adjusted for the same covariates. Results in bold indicate *p*-values < .05. $\Delta R^2$ represents the proportion of variance in the outcome uniquely explained by the interaction term. Sample sizes vary across models due to missing data.

Abbreviations: ACC, anterior cingulate cortex; CI, confidence interval; DepS, subclinical depressive symptoms; ERC, entorhinal cortex; FDR, false discovery rate; HPC, hippocampus; PCC, posterior cingulate cortex; PHC, parahippocampal cortex; PRC, perirhinal cortex; REM, rapid eye movement; RRS, Rumination Response Scale; ROI, region of interest; SD, standard deviation; SE, sleep efficiency; STAI-B, Form Y-B of the State-Trait Anxiety Inventory; TST, total sleep time; WASO, wake after sleep onset.

**TABLE S6. Significant interaction between normalized REM sleep theta power and worry on attention/processing speed performances and post-hoc simple slope analyses**

| Interaction term | Cognitive composite | Interaction analyses | | | | | Post-hoc analyses | | |
|---|---|---|---|---|---|---|---|---|---|
| | | n | B [95% CI] | Standardized β [95% CI] | *p*-value | FDR-corrected | $\Delta R^2$ | Level | B [95% CI] | *p*-value |
| Normalized REM sleep theta power × Worry | Attention / Processing speed | 87 | -0.0051 [-0.0087, -0.0016] | -0.31 [-0.51, -0.09] | **.0044** | **.0176** | .08 | -1SD | 0.0368 [-0.0188, 0.0968] | .1950 |
| | | | | | | | | Mean | -0.0198 [-0.0533, 0.0157] | .2790 |
| | | | | | | | | +1SD | -0.0763 [-0.1221, -0.0292] | **.0040** |

NOTE. Result of the significant sleep parameter × worry (PSWQ score) interaction on attention/processing speed performance, surviving FDR correction (Benjamini-Hochberg procedure, applied within each sleep parameter). The interaction model was adjusted for age, sex, education, and apnea-hypopnea index. Post-hoc simple-slope models were adjusted for the same covariates. Results in bold indicate *p*-values < .05. $\Delta R^2$ represents the proportion of variance in the outcome uniquely explained by the interaction term.

Abbreviations: CI, confidence interval; FDR, false discovery rate; PSWQ, Penn State Worry Questionnaire; REM, rapid eye movement; SD, standard deviation.

**TABLE S7. Sensitivity interaction model between normalized REM sleep theta power and worry on attention/processing speed performances, with additional covariate adjustment**

| Interaction term | Cognitive composite | Additional covariate | n | Standardized β [95% CI] | *p*-value |
| --- | --- | --- | --- | --- | --- |
| Normalized REM sleep theta power × Worry | Attention / Processing speed | Depressive symptoms | 87 | -0.34 [-0.54, -0.13] | **.0011** |
| | | Anxiety symptoms | 87 | -0.31 [-0.51, -0.09] | **.0047** |
| | | Brooding | 86 | -0.29 [-0.51, -0.08] | **.0092** |

NOTE. Results of the sensitivity analysis re-estimating the sleep parameter × worry (PSWQ score) interaction on attention/processing speed performance that survived FDR correction in the primary analysis (Table S6). The interaction model was adjusted for age, sex, education, apnea-hypopnea index, as well as for depressive symptoms (GDS score), anxiety symptoms (STAI-B score), or brooding (RRS-brooding score), separately. The result in bold indicates $p$-value $< .05$.

Abbreviations: CI, confidence interval; FDR, false discovery rate; PSWQ, Penn State Worry Questionnaire; REM, rapid eye movement.

**TABLE S8. Sensitivity interaction model between normalized REM sleep theta power and worry on attention/processing speed performances, including participants with severe OSA**

| Interaction term | Cognitive composite | n | Standardized β [95% CI] | *p*-value |
| --- | --- | --- | --- | --- |
| Normalized REM sleep theta power × Worry | Attention / Processing speed | 120 | -0.22 [-0.41, -0.02] | **.0168** |

NOTE. Results of the sensitivity analysis re-estimating, in the full sample including participants with severe OSA, the sleep parameter × worry (PSWQ score) interaction on attention/processing speed performance that survived FDR correction in the primary analysis (Table S6). The interaction model was adjusted for age, sex, education, and apnea-hypopnea index. The result in bold indicates $p$-value $< .05$.

Abbreviations: CI, confidence interval; FDR, false discovery rate; PSWQ, Penn State Worry Questionnaire; REM, rapid eye movement.

**TABLE S9. Significant interactions between sleep parameters and psychoaffective symptoms and repetitive negative thinking on cognitive change over time and post-hoc simple-slope analyses**

| Interaction term | Cognitive composite | Interaction analyses | | | | | | Post-hoc analyses | | | |
|---|---|---|---|---|---|---|---|---|---|---|---|
| | | n | B [95% CI] | Standardized β [95% CI] | *p*-value | FDR-corrected | $\Delta R^2$ | Group / Level | n | B [95% CI] | *p*-value |
| **Depressive symptoms** | | | | | | | | | | | |
| TST × DepS status | Executive Functioning | 62 | 0.0064 [0.0021, 0.0105] | 0.70 [0.23, 1.11] | **.0050** | **.0200** | .11 | NoDepS | 31 | -0.0023 [-0.0059, 0.0026] | .2191 |
| | | | | | | | | DepS | 31 | 0.0047 [0.0009, 0.0083] | **.0062** |
| WASO × DepS status | Executive Functioning | 62 | -0.0113 [-0.0176, -0.0044] | -0.83 [-1.22, -0.34] | **.0007** | **.0028** | .15 | NoDepS | 31 | 0.0049 [-0.0007, 0.0106] | .0638 |
| | | | | | | | | DepS | 31 | -0.0065 [-0.0112, -0.0009] | **.0126** |
| SE × DepS status | Executive Functioning | 62 | 0.0497 [0.0212, 0.0784] | 0.86 [0.38, 1.26] | **.0004** | **.0016** | .17 | NoDepS | 31 | -0.0194 [-0.0475, 0.0050] | .0820 |
| | | | | | | | | DepS | 31 | 0.0300 [0.0038, 0.0500] | **.0056** |
| **Brooding** | | | | | | | | | | | |
| TST × Brooding | Executive Functioning | 61 | 0.0016 [0.0005, 0.0033] | 0.36 [0.11, 0.65] | **.0057** | **.0228** | .10 | -1SD | | -0.0026 [-0.0067, 0.0006] | .1090 |
| | | | | | | | | Mean | | 0.0006 [-0.0016, 0.0027] | .5720 |
| | | | | | | | | +1SD | | 0.0038 [0.0011, 0.0077] | **.0130** |
| WASO × Brooding | Executive Functioning | 61 | -0.0024 [-0.0039, -0.0004] | -0.36 [-0.57, -0.06] | **.0104** | **.0416** | .09 | -1SD | | 0.0048 [-0.0004, 0.0101] | .0660 |
| | | | | | | | | Mean | | 0.0000 [-0.0037, 0.0037] | 1.0000 |
| | | | | | | | | +1SD | | -0.0048 [-0.0092, 0.0006] | .0760 |
| SE × Brooding | Executive Functioning | 61 | 0.0098 [0.0031, 0.0171] | 0.34 [0.11, 0.56] | **.0079** | **.0316** | .10 | -1SD | | -0.0190 [-0.0409, 0.0040] | .0960 |
| | | | | | | | | Mean | | 0.0004 [-0.0138, 0.0166] | .9310 |
| | | | | | | | | +1SD | | 0.0199 [0.0017, 0.0384] | **.0350** |
| **Worry** | | | | | | | | | | | |
| Awakening index × Worry | PACC-5 | 63 | 0.0182 [-0.0021, 0.0336] | 0.33 [-0.04, 0.57] | **.0086** | **.0344** | .09 | -1SD | | -0.1079 [-0.3173, 0.1762] | .5080 |
| | | | | | | | | Mean | | 0.1041 [-0.0612, 0.2807] | .1960 |
| | | | | | | | | +1SD | | 0.3162 [0.0104, 0.5675] | **.0410** |

NOTE. Results of significant sleep parameter × depressive symptoms (DepS status), brooding (RRS-brooding score), or worry (PSWQ score) interactions on change in cognitive performance, surviving FDR correction (Benjamini-Hochberg procedure, applied within each sleep parameter). Interaction models were adjusted for age, sex, education, apnea-hypopnea index, baseline cognitive performance, and intervention arm, as well as anxiety symptoms (STAI-B score) for models involving DepS status. Post-hoc simple-slope models were adjusted for the same covariates. Results in bold indicate *p*-values < .05. $\Delta R^2$ represents the proportion of variance in the outcome uniquely explained by the interaction term. Sample sizes vary across models due to missing data.

Abbreviations: CI, confidence interval; DepS, subclinical depressive symptoms; FDR, false discovery rate; PACC-5, Preclinical Alzheimer’s Cognitive Composite 5; PSWQ, Penn State Worry Questionnaire; RRS, Rumination Response Scale; SD, standard deviation; SE, sleep efficiency; TST, total sleep time; WASO, wake after sleep onset.

**TABLE S10. Sensitivity interaction models between sleep parameters and psychoaffective symptoms and repetitive negative thinking on cognitive change over time, with additional covariate adjustment**

| Interaction term | Cognitive composite | Additional covariate | n | $n_{NoDepS}$ | $n_{DepS}$ | Standardized β [95% CI] | *p*-value |
| --- | --- | --- | --- | --- | --- | --- | --- |
| **Depressive symptoms** | | | | | | | |
| TST × DepS status | Executive Functioning | Worry | 62 | 31 | 31 | 0.70 [0.22, 1.14] | **.0056** |
| WASO × DepS status | Executive Functioning | Worry | 62 | 31 | 31 | -0.85 [-1.27, -0.36] | **.0005** |
| SE × DepS status | Executive Functioning | Worry | 62 | 31 | 31 | 0.87 [0.40, 1.27] | **.0004** |
| **Brooding** | | | | | | | |
| TST × Brooding | Executive Functioning | Anxiety symptoms | 61 | | | 0.39 [0.15, 0.68] | **.0032** |
| | | Worry | 61 | | | 0.36 [0.11, 0.67] | **.0059** |
| WASO × Brooding | Executive Functioning | Anxiety symptoms | 61 | | | -0.39 [-0.60, -0.07] | **.0068** |
| | | Worry | 61 | | | -0.36 [-0.57, -0.05] | **.0103** |
| SE × Brooding | Executive Functioning | Anxiety symptoms | 61 | | | 0.36 [0.13, 0.58] | **.0054** |
| | | Worry | 61 | | | 0.34 [0.10, 0.57] | **.0086** |
| **Worry** | | | | | | | |
| Awakening index × Worry | PACC-5 | Depressive symptoms | 63 | | | 0.34 [-0.03, 0.58] | **.0088** |
| | | Anxiety symptoms | 63 | | | 0.32 [-0.05, 0.55] | **.0119** |
| | | Brooding | 62 | | | 0.28 [-0.10, 0.56] | **.0397** |

NOTE. Results of sensitivity analyses re-estimating the sleep parameter × depressive symptoms (DepS status), brooding (RRS-brooding score), or worry (PSWQ score) interactions on change in cognitive performance that survived FDR correction in the primary analysis (Table S9). Interaction models were adjusted for age, sex, education, and apnea-hypopnea index, baseline cognitive performance, and intervention arm. Models involving DepS status were additionally adjusted for anxiety symptoms (STAI-B score), as in the primary analyses, and, for the present sensitivity analyses, for worry (PSWQ score). Models involving brooding were additionally adjusted for anxiety symptoms (STAI-B score) or worry (PSWQ score), separately. Models involving worry were additionally adjusted for depressive symptoms (GDS score), anxiety symptoms (STAI-B score), or brooding (RRS-brooding score), separately. Results in bold indicate *p*-values $< .05$. Sample sizes vary across models due to missing data.

Abbreviations: CI, confidence interval; DepS, subclinical depressive symptoms; FDR, false discovery rate; OSA, obstructive sleep apnea; PACC-5, Preclinical Alzheimer’s Cognitive Composite 5; PSWQ, Penn State Worry Questionnaire; RRS, Rumination Response Scale; SE, sleep efficiency; TST, total sleep time; WASO, wake after sleep onset.

**TABLE S11. Sensitivity interaction models between sleep parameters and psychoaffective symptoms and repetitive negative thinking on cognitive change over time, including participants with severe OSA**

| Interaction term | Cognitive composite | n | $n_{NoDepS}$ | $n_{DepS}$ | Standardized β [95% CI] | *p*-value |
| --- | --- | --- | --- | --- | --- | --- |
| **Depressive symptoms** | | | | | | |
| TST × DepS status | Executive Functioning | 81 | 40 | 41 | 0.45 [0.03, 0.88] | .0593 |
| WASO × DepS status | Executive Functioning | 81 | 40 | 41 | -0.70 [-1.10, -0.27] | **.0016** |
| SE × DepS status | Executive Functioning | 81 | 40 | 41 | 0.68 [0.26, 1.07] | **.0020** |
| **Brooding** | | | | | | |
| TST × Brooding | Executive Functioning | 80 | | | 0.45 [0.15, 0.72] | **.0027** |
| WASO × Brooding | Executive Functioning | 80 | | | -0.15 [-0.50, 0.12] | .2116 |
| SE × Brooding | Executive Functioning | 80 | | | 0.23 [-0.05, 0.51] | .0558 |
| **Worry** | | | | | | |
| Awakening index × Worry | PACC-5 | 82 | | | 0.24 [0.05, 0.50] | **.0115** |

NOTE. Results of sensitivity analyses re-estimating, in the full sample including participants with severe OSA, the sleep parameter × depressive symptoms (DepS status), brooding (RRS-brooding score), or worry (PSWQ score) interactions on change in cognitive performance that survived FDR correction in the primary analysis (Table S9). Interaction models were adjusted for age, sex, education, apnea-hypopnea index, baseline cognitive performance, and intervention arm, as well as anxiety symptoms (STAI-B score) for models involving DepS status. Results in bold indicate *p*-values < .05. Sample sizes vary across models due to missing data.

Abbreviations: CI, confidence interval; DepS, subclinical depressive symptoms; FDR, false discovery rate; OSA, obstructive sleep apnea; PACC-5, Preclinical Alzheimer’s Cognitive Composite 5; PSWQ, Penn State Worry Questionnaire; RRS, Rumination Response Scale; SE, sleep efficiency; TST, total sleep time; WASO, wake after sleep onset.

### The Medit-Ageing Research Group

**TABLE S12. Collaborators - The Medit-Ageing Research Group**

| Name | Affiliation/Location | Role | Contribution |
|---|---|---|---|
| Eider M. Arenaza-Urquijo, PhD | Institut National de la Santé et de la Recherche Médicale, Caen, France | Postdoctoral researcher | Study design; Acquisition, analysis, or interpretation of data |
| Florence Allais, BA | EUCLID/F-CRIN Clinical Trials Platform, Bordeaux, France | Data manager | Data management |
| Julien Asselineau, PhD | EUCLID/F-CRIN Clinical Trials Platform, Bordeaux, France | Statistician | Analysis of data |
| Sebastian Baez Lugo, MSc | University of Geneva, Geneva, Switzerland | PhD student | Acquisition, analysis, or interpretation of data |
| Alexandre Bejanin, PhD | Institut National de la Santé et de la Recherche Médicale, Caen, France | Postdoctoral researcher | Acquisition, analysis, or interpretation of data |
| Anne Chocat, MD | Institut National de la Santé et de la Recherche Médicale, Caen, France | Physician | Inclusion of participants |
| Fabienne Collette, PhD | University of Liege, Liege, Belgium | Group leader | Obtained funding; Study design |
| Sophie Dautricourt, MD, MSc | Institut National de la Santé et de la Recherche Médicale, Caen, France | PhD student | Acquisition, analysis, or interpretation of data |
| Eglantine Ferrand-Devouge, MD, MSc | Institut National de la Santé et de la Recherche Médicale, Caen, France | Physician | Inclusion of participants |
| Hélène Esperou, MD | Institut National de la Santé et de la Recherche Médicale, Paris, France | Group leader | Sponsor |
| Eric Frison, MD | EUCLID/F-CRIN Clinical Trials Platform, Bordeaux, France | Methodologist | Study design; Interpretation of data |
| Julie Gonneaud, PhD | Institut National de la Santé et de la Recherche Médicale, Caen, France | Postdoctoral Researcher | Acquisition, analysis, or interpretation of data; Administrative, technical, or material support |

| | | | |
| --- | --- | --- | --- |
| Olga Klimecki, PhD | University of Geneva, Geneva, Switzerland | Neurologist | Obtained funding; Study design |
| Valérie Lefranc, BA | Institut National de la Santé et de la Recherche Médicale, Caen, France | Clinical research assistant | Acquisition, analysis, or interpretation of data; Administrative, technical, or material support |
| Antoine Lutz, PhD | Institut National de la Santé et de la Recherche Médicale, Lyon, France | Group leader | Obtained funding; Study design |
| Jose-Luis Molinuevo, MD, PhD | Institut d'Investigacions Biomèdiques August Pi i Sunyer, Barcelona, Spain | Group leader | Obtained funding; Study design |
| Léo Paly, MSc | Institut National de la Santé et de la Recherche Médicale, Caen, France | Neuropsychologist | Acquisition, analysis, or interpretation of data |
| Géraldine Poisnel, PhD | Institut National de la Santé et de la Recherche Médicale, Caen, France | Research engineer /Researcher | Obtained funding; Study design; Acquisition, analysis, or interpretation of data; Administrative, technical, or material support |
| Florence Requier, MSc | University of Liege, Liege, Belgium | PhD student | Acquisition, analysis, or interpretation of data |
| Eric Salmon, MD, PhD | University of Liege, Liege, Belgium | Group leader | Obtained funding; Study design |
| Siya Sherif, PhD | Institut National de la Santé et de la Recherche Médicale, Caen, France | Research engineer | Acquisition, analysis, or interpretation of data; Administrative, technical, or material support |
| Matthieu Vanhoutte, PhD | Institut National de la Santé et de la Recherche Médicale, Caen, France | Postdoctoral researcher | Acquisition, analysis, or interpretation of data; Administrative, technical, or material support |
| Patrik Vuilleumier, MD | University of Geneva, Geneva, Switzerland | Group leader | Obtained funding; Study design |
| Miranka Wirth, PhD | Deutsches Zentrum für Neurodegenerative | Group leader | Study design |

Erkrankungen, Dresden,
Germany
